# From Single-Cell Transcriptome to Secreted Protein: A Multi-Platform Evaluation of VEGF-A as a Diagnostic Analyte and as a Therapeutic Target in Pancreatic Neoplasia

**DOI:** 10.64898/2026.12.03.26369615

**Authors:** Phuong-Uyen Nguyen-Hoang, Duy Truong Pham, Vladimir Itskov, Melissa L. Fishel, Rosalie Ann Carr, Michele T. Yip-Schneider, C. Max Schmidt, Thoa T. Tran

**Author notes:** Corresponding authors: C. Max Schmidt, Indiana University School of Medicine, 545 Barnhill Drive EH521, Indianapolis, IN 46202, USA., Thoa T. Tran, MS 2031, Department of Surgery, Indiana University School of Medicine, 635 Barnhill Drive, Indianapolis, IN 46202, USA.

## Abstract

**Background:** Cyst fluid vascular endothelial growth factor A (VEGF-A) separates serous cystic neoplasm (SCN) from intraductal papillary mucinous neoplasm (IPMN), a differential imaging frequently cannot resolve. For several receptors the molecule identifying a lesion has become the molecule therapy is directed at.

**Objective:** To determine whether VEGF-A can direct a therapy to the cells bearing its receptor in pancreatic neoplasia.

**Design:** Two single-cell RNA-sequencing cohorts (103,934 and 60,559 cells), proteomes of 370 pancreatic tissue specimens and VEGF-A immunoassay of 163 cyst and duct fluid specimens, read against four properties required of a ligand for receptor-directed delivery.

**Results:** VEGFA transcript was distributed across epithelial, fibroblast, myeloid and mast compartments, highest in mast and myeloid cells. Endothelial cells carried every VEGF receptor signature while supplying about 1% of VEGFA-positive cells; no receptor marked the epithelial compartment. KDR was recovered from 4 of 370 tissue specimens (1.1%), while FLT1 (93.5%) and NRP1 (99.7%) differed between normal and carcinoma by only 1.5- to 1.6-fold. VEGF-A ranked at the 98.3rd percentile of between-patient dispersion pooled across diagnoses, the 72.2nd within IPMN. For SCN against IPMN at 8,500 pg/mL, sensitivity was 96.3% and specificity 93.2% (positive likelihood ratio 14.1, 95% CI 6.0 to 32.9); sensitivity for invasive IPMN was 18.2% (2 of 11).

**Conclusion:** VEGF-A distinguishes SCN from IPMN but does not identify invasion. Its receptors belong to the vascular rather than the epithelial compartment, so it is not positioned as a targeting ligand. Diagnostic utility and suitability for targeted delivery are separable properties.

**Key messages:** *What is already known on this topic?:* Cyst fluid VEGF-A distinguishes serous cystic neoplasm from mucinous lesions, and for several receptors the molecule that identifies a lesion has become the molecule a therapy is directed at.

*What this study adds?:* Following VEGF-A from transcript to secreted protein in the same disease shows that its receptors mark the vascular endothelium rather than the epithelial compartment, that the receptor conferring selectivity is recovered from 1.1% of tissue specimens while the abundant receptors differ from normal tissue by under twofold, and that the ligand is among the most variable proteins between patients.

*How might this study affect research, practice, or policy?:* Diagnostic performance does not establish suitability as a targeting ligand, and the four target properties set out here can be tested against existing data before construct development begins; in practice, cyst fluid VEGF-A should be used for the serous-versus-mucinous distinction rather than for detecting invasion.

## Introduction

Pancreatic ductal adenocarcinoma is projected to become a leading cause of cancer death and remains among the most lethal human malignancies^1,2^. The clearest opportunities to change that outcome lie at the two ends of the disease: identifying the precursor lesions that will progress and finding something in established tumors that a therapy can be aimed at. Pancreatic cystic lesions are detected incidentally in a substantial fraction of abdominal imaging studies, and management rests on consensus guidelines built on imaging morphology and cyst fluid analysis^3–5^. Morphology is an imprecise instrument: endoscopic ultrasound distinguishes mucinous from non-mucinous lesions with 41% to 52% accuracy, invasive disease is found in only 11% to 15% of resections, and those operations carry complications in about 18% of patients^6,7^, while the resection threshold is being lowered towards main pancreatic duct calibers of 5 to 7 mm^8^. At the other end of the disease, established pancreatic ductal adenocarcinoma presents dense desmoplastic stroma, elevated interstitial pressure and sparse perfusion^9–13^, so a therapy that is to reach the malignant cell at all must be directed there deliberately.

Cyst fluid vascular endothelial growth factor A (VEGF-A) is, on the first problem, a success. Serous cystic neoplasm (SCN) and intraductal papillary mucinous neoplasm (IPMN) are the pair that matters most during surveillance: they resemble one another on cross-sectional imaging yet differ fundamentally in natural history, SCN being benign and observable while IPMN carries malignant potential. High cyst fluid VEGF-A identifies SCN across an initial series^14^, a combined test with carcinoembryonic antigen^15^, a prospective biomarker risk score^16^ and endoscopic surveillance^17^, alongside carcinoembryonic antigen alone^18^, glucose^19^ and molecular panels^20,21^. That success invites an expectation with real precedent behind it: for somatostatin receptors in neuroendocrine tumors and for prostate-specific membrane antigen in prostate cancer, the molecule that identifies the lesion on imaging is the molecule the therapy is directed at, VEGF-A is an unusually strong case for that expectation, since the ligand and its receptors are among the best characterized in vascular biology and the receptors internalize on binding^22–27^. The therapeutic record contradicts it. Bevacizumab with gemcitabine^28^, bevacizumab with gemcitabine and erlotinib^29^, axitinib^30^, aflibercept^31^ and sorafenib^32^ each failed their primary endpoint in randomized phase 3 trials in advanced pancreatic ductal adenocarcinoma, and meta-analysis found a small progression-free but no overall survival effect^33^, whereas sunitinib doubled progression-free survival in hypervascular pancreatic neuroendocrine tumours^34^. Those trials tested one use of the molecule, blockade of the ligand to starve the tumor of its vasculature. Their failure does not by itself settle a different use, in which the ligand is not blocked but borrowed, as the address on a conjugate carrying a payload to the cells that bear its receptor.

We therefore asked whether VEGF-A could serve as the ligand directing a therapy to the cells that bear its receptor in pancreatic neoplasia, following the same molecule from transcript to secreted protein in the disease in which its diagnostic value is established. We read measurements from two independent single-cell cohorts, a 370-specimen tissue proteome and 163 cyst and duct fluid specimens against four properties any ligand must have for receptor-directed delivery to work: whether the receptor is on the cell a payload must enter, whether it distinguishes tumor from normal tissue, whether an administered ligand would be outcompeted by the endogenous pool it joins, and whether target availability is reproducible enough between patients to be dosed against. These are properties of the target rather than of any construct, so a target that fails them cannot be rescued by affinity maturation, linker redesign or dose escalation.

## Methods

Detailed methods, including annotation marker sets, gene set definitions, compartment scores and the full statistical specification with sensitivity analyses, are given in online supplemental methods.

### Single-cell data

Publicly available single-cell RNA-sequencing datasets of treatment-naive human pancreatic tissue were obtained from the Gene Expression Omnibus. GSE278688 (SubSeries of SuperSeries GSE278694)^35^ forms part of a study of neural invasion in pancreatic ductal adenocarcinoma; we used only its single-cell tissue samples and none of the spatial data, and no analysis presented here addresses neural invasion. After exclusion of peripheral blood these comprised 18 tissue samples (5 adjacent normal, 13 primary tumors; 103,934 cells after quality control). GSE197177^36^ comprised 8 tissue samples from 4 patients (1 adjacent normal, 3 primary tumor, 4 hepatic metastasis; 60,559 cells). Analyses used Seurat v5.3.1^37^ in R v4.3.2, with filtering thresholds in online supplemental table S1, per-specimen diagnostics in online supplemental figures S1–S10, cluster markers in online supplemental tables S2 and S3 and composition per specimen in online supplemental tables S4– S7. Differential abundance between tumor and adjacent normal tissue was quantified by generalized linear mixed model with patient as a random intercept (online supplemental tables S8 and S9); the structural limitation of this comparison in GSE197177 is set out in online supplemental note 1. For each cell type, genes were ranked by average log2 fold change relative to all other cells and tested for Gene Ontology biological process enrichment by gene set enrichment analysis^38^ (gseGO, clusterProfiler^39^), with Benjamini-Hochberg-adjusted P less than 0.05 considered significant (online supplemental tables S15 and S16); leading-edge membership was resolved from Entrez gene identifiers. Per-cell signature scores were computed with UCell^40^ (online supplemental tables S10–S14 and S17).

### Tissue proteomics

Quantitative proteomic profiles were obtained for 370 pancreatic tissue specimens: non-diseased pancreas (n = 45), normal-adjacent tissue (n = 102), low-grade IPMN (n = 30), high-grade IPMN (n = 26), invasive IPMN (n = 8), pancreatic ductal adenocarcinoma (n = 145) and other lesions (n = 14), yielding 10,246 quantified protein groups acquired by data-independent acquisition^41^ and processed in Spectronaut. The search space contained only the canonical VEGF-A sequence, so no isoform-level inference is possible. Recovery is reported throughout as the proportion of specimens in which a protein was quantified, a property of the measurement rather than of surface availability. Because untargeted mass spectrometry produces values missing not at random for low-abundance secreted proteins^42^, detection and abundance were analyzed as separate outcomes and no values were imputed. Histologic group proved confounded with acquisition order, so analyses of disease-associated change are restricted to the 109 specimens acquired on a single plate within a single run window, and dispersion analyses to the 156 specimens in that window.

### VEGF-A immunoassay

VEGF-A was measured by quantitative sandwich enzyme-linked immunosorbent assay (Quantikine, R&D Systems, Minneapolis, Minnesota, USA), with cyst and duct fluid assayed at 1:20 dilution and serum undiluted. The resected cohort comprised 163 cyst and duct fluid specimens with surgical pathology as given in table 3a, invasive IPMN treated as the malignant form throughout. This is the same specimen series reported previously^16^, with identical diagnostic group counts, so the analyses presented here are a reanalysis of a published series rather than an independent replication. An independent endoscopic ultrasound-guided fine-needle aspiration surveillance cohort of 31 patients with suspected SCN was analyzed separately and is reported as exploratory.

### Statistical analysis

All tests were two-sided. Diagnostic performance is reported as sensitivity and specificity at the two previously published thresholds of 5,000^15^ and 8,500 pg/mL^14^ with 95% Wilson score confidence intervals, and likelihood ratios with intervals by the method of Simel; areas under the receiver operating characteristic curve are secondary, with percentile intervals from 4,000 stratified bootstrap resamples. Predictive values are not reported, because they depend on the composition of a surgical cohort enriched for lesions selected for operation. Detection proportions were compared by the Cochran-Armitage trend test and modelled by logistic regression on ordered group with proteome depth as a covariate; quantity among detected specimens was compared by Kruskal-Wallis test, an omnibus test of group difference. Label-free intensities were not compared between different proteins. Between-specimen dispersion was the standard deviation of log2 quantity among detected specimens for the 9,677 proteins recovered from at least 20 specimens, expressed as a percentile of the abundance-adjusted residual. Per-cell tests treat cells as independent observations and are reported descriptively alongside effect sizes. No multiplicity adjustment was applied, no cut-off was selected from these data, and analyses were not preregistered.

## Results

### Cellular landscape of pancreatic tissue in two cohorts

Unsupervised clustering of GSE278688^35^ resolved 17 clusters consolidated into 8 tissue-resident populations by canonical marker expression (figure 1A–C): T, B, natural killer (NK), myeloid, mast, epithelial, fibroblast and endothelial cells. GSE197177^36^ resolved 24 clusters annotated to 8 types (figure 1D–F), with monocytes and macrophages separating and no distinct NK population; the cohorts share 7 of 8 annotated types. Cell-type composition differed between tumor and adjacent normal tissue in both cohorts (figure 2), with fibroblast and endothelial enrichment in tumor concordant across both. In GSE197177 epithelial cells were enriched in normal rather than tumor tissue, because that cohort contains a single adjacent normal sample that is 61% epithelial; its odds ratios and significance values are therefore reported descriptively only, and we treat GSE278688 as the primary compositional result.

**Figure 1.**
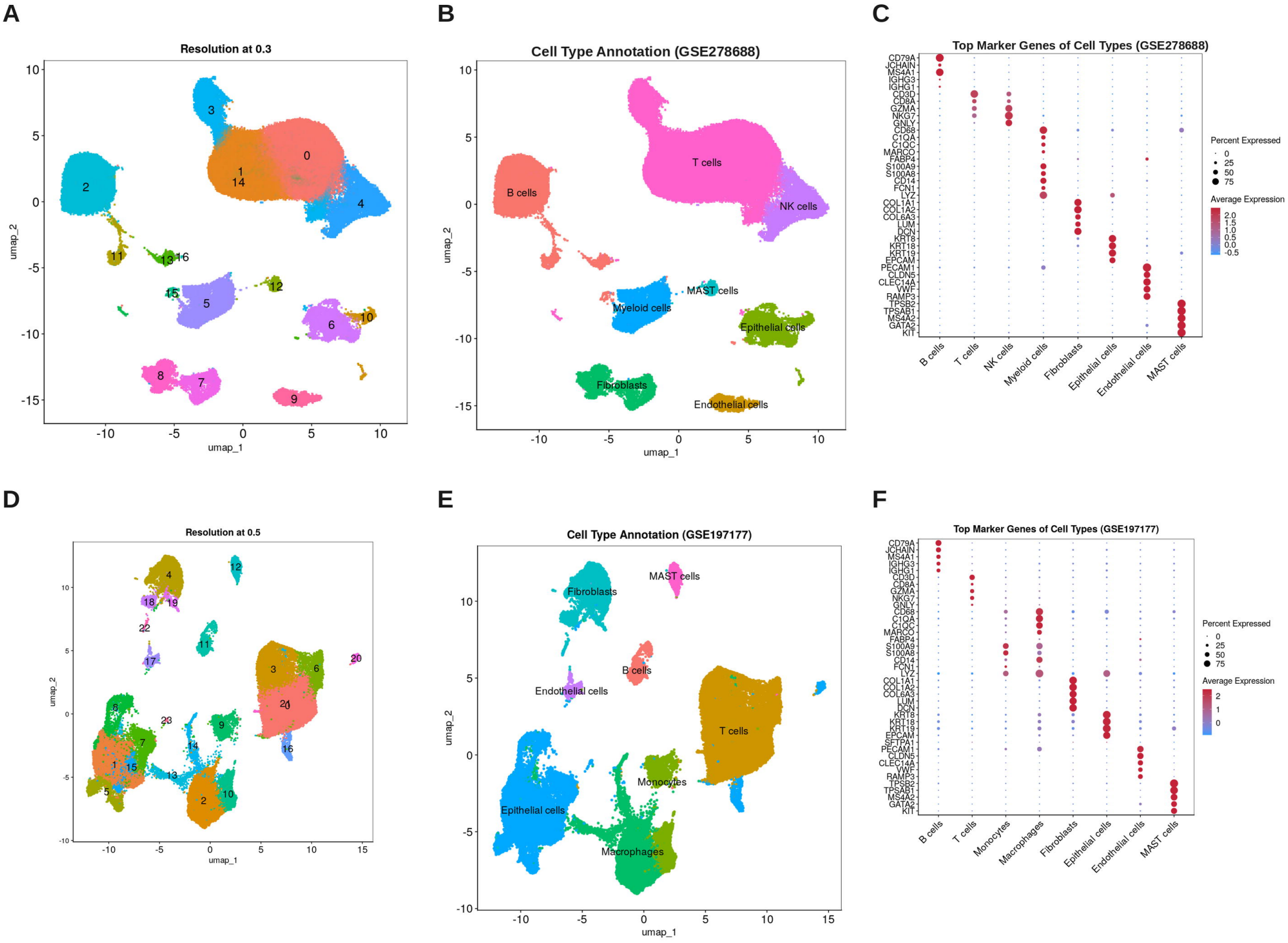
Cellular landscape of pancreatic tissue in two independent single-cell cohorts. (A) Uniform manifold approximation and projection (UMAP) of 103,934 tissue-resident cells from GSE278688 after exclusion of peripheral blood, colored by unsupervised cluster (resolution 0.3). (B) The same embedding colored by annotated cell type. (C) Canonical marker gene expression across annotated cell types in GSE278688; dot size indicates the percentage of cells expressing each gene, color indicates scaled average expression. (D) UMAP of 60,559 cells from GSE197177 colored by cluster (resolution 0.5). (E) The same embedding colored by annotated cell type. (F) Canonical marker expression in GSE197177.

**Figure 2.**
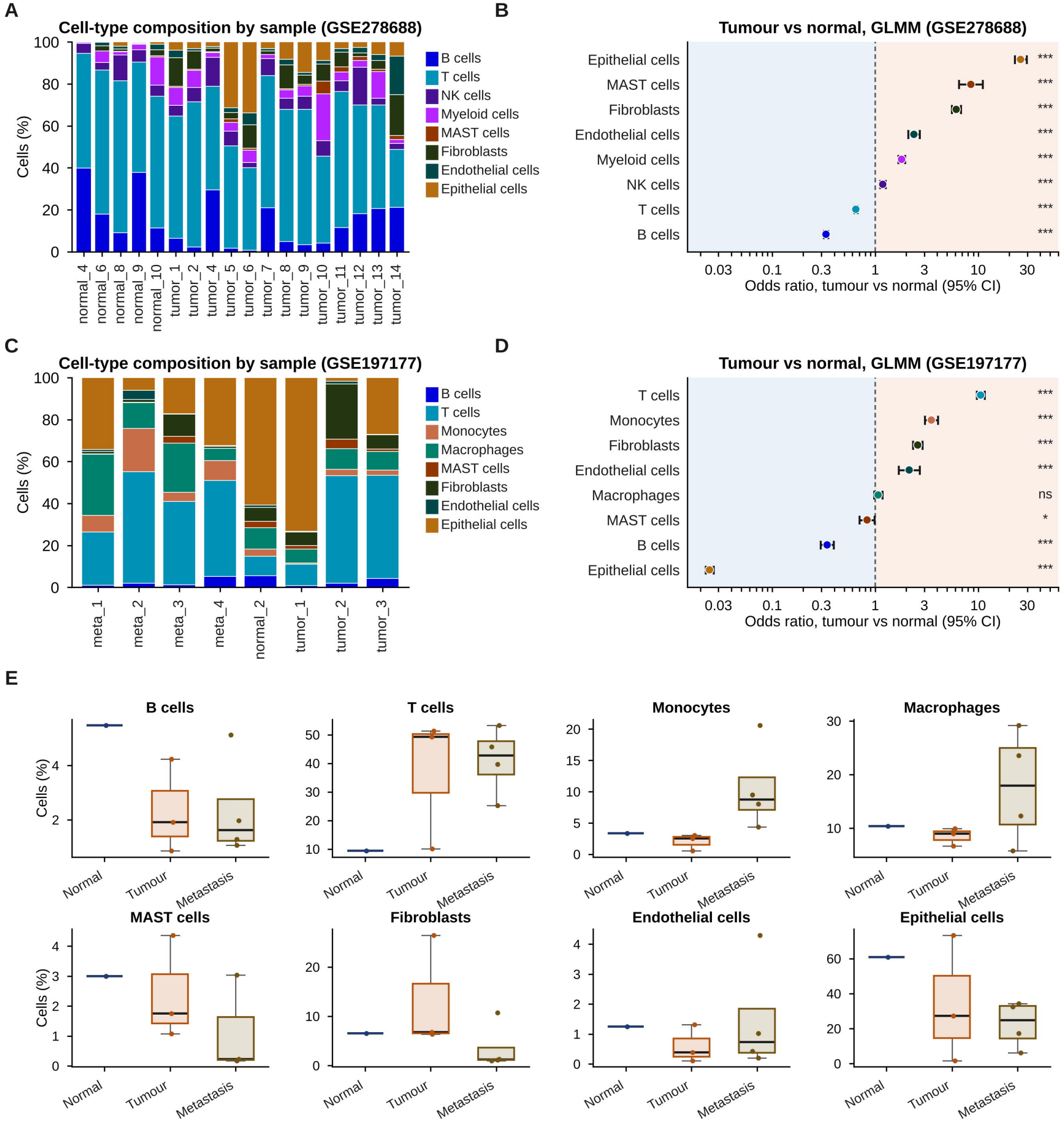
Tumor-associated remodeling of cellular composition. (A) Proportion of each annotated cell type per GSE278688 sample (5 adjacent normal, 13 primary tumor). (B) Odds ratios (points) and 95% confidence intervals (bars) for each cell type in tumor versus adjacent normal tissue in GSE278688, by generalized linear mixed model of cell counts with patient as a random intercept; values above 1 indicate enrichment in tumor (log scale). (C) Proportion of each cell type per GSE197177 sample (1 adjacent normal, 3 primary tumors, 4 hepatic metastasis). (D) Odds ratios (95% confidence interval) in GSE197177; epithelial cells are enriched in normal tissue in this cohort, opposite to GSE278688. (E) Proportion of each cell type per sample across adjacent normal, primary tumor and hepatic metastasis in GSE197177. Boxes show median and interquartile range, whiskers extend to 1.5 times the interquartile range, points are individual samples. ***P < 0.001; *P < 0.05; NS, not significant.

### VEGFA production is weighted toward mast and myeloid cells

VEGFA transcript was detected in epithelial, fibroblast, myeloid, mast and endothelial compartments in both cohorts and was not lineage restricted, with a reproducible ranking across compartments (figure 5A and C). Mast and myeloid cells showed the highest median expression in both, with epithelial cells and fibroblasts showing substantial expressing fractions at lower medians. Endothelial cells ranked sixth of eight in both cohorts, supplying approximately 1% of VEGFA-positive cells while carrying the entire receptor signature. Mast and myeloid cells are established sources of VEGF-A in tumor tissue^43–48^, so this ranking is consistent with the known cellular origins of the ligand rather than with production by the epithelial compartment. Neoplastic epithelium was not the dominant per-cell source in either cohort: its median was at or near zero in GSE278688 and mid-rank in GSE197177, where it is among the largest compartments (n = 17,469 cells) and therefore contributes a substantial aggregate share at an unremarkable per-cell level. VEGFA was higher in tumor than adjacent normal tissue in every annotated cell type in GSE278688 (figure 5B), but distributions were strongly zero-inflated in every compartment, so the signal reflects an increase in the proportion of expressing cells rather than higher per-cell expression; in GSE197177 the increase from adjacent normal to primary tumor was not sustained in hepatic metastases (figure 5D).

### Receptor-associated transcriptional signatures and inhibitor-weighted stromal annotation

Gene set enrichment analysis of ranked cell-type marker lists yielded 229 significant Gene Ontology biological process terms across 7 cell types in GSE278688 and 445 terms across 6 cell types in GSE197177 (figure 3). Resolving leading-edge membership for the VEGF axis gave a clear compartmental separation (table 1). KDR, FLT1, NRP1 and NRP2 appeared in the leading edges of 48 enriched terms in the GSE278688 endothelium (KDR 46, NRP1 46, FLT1 41, NRP2 36) and 72 in GSE197177 (KDR 72, NRP1 68, FLT1 57), driving angiogenesis, blood vessel development, endothelial cell proliferation and vasculogenesis terms, and no VEGF receptor entered an epithelial leading edge in either cohort. NRP1 also appeared in 40 macrophage leading edges in GSE197177 and NRP2 in 7 fibroblast terms, so receptor-family membership is not exclusively endothelial; it is the endothelium alone in which the receptor set ranks as a defining marker signature. These are transcriptional signatures; receptor activity and cell-surface availability were not measured.

**Figure 3.**
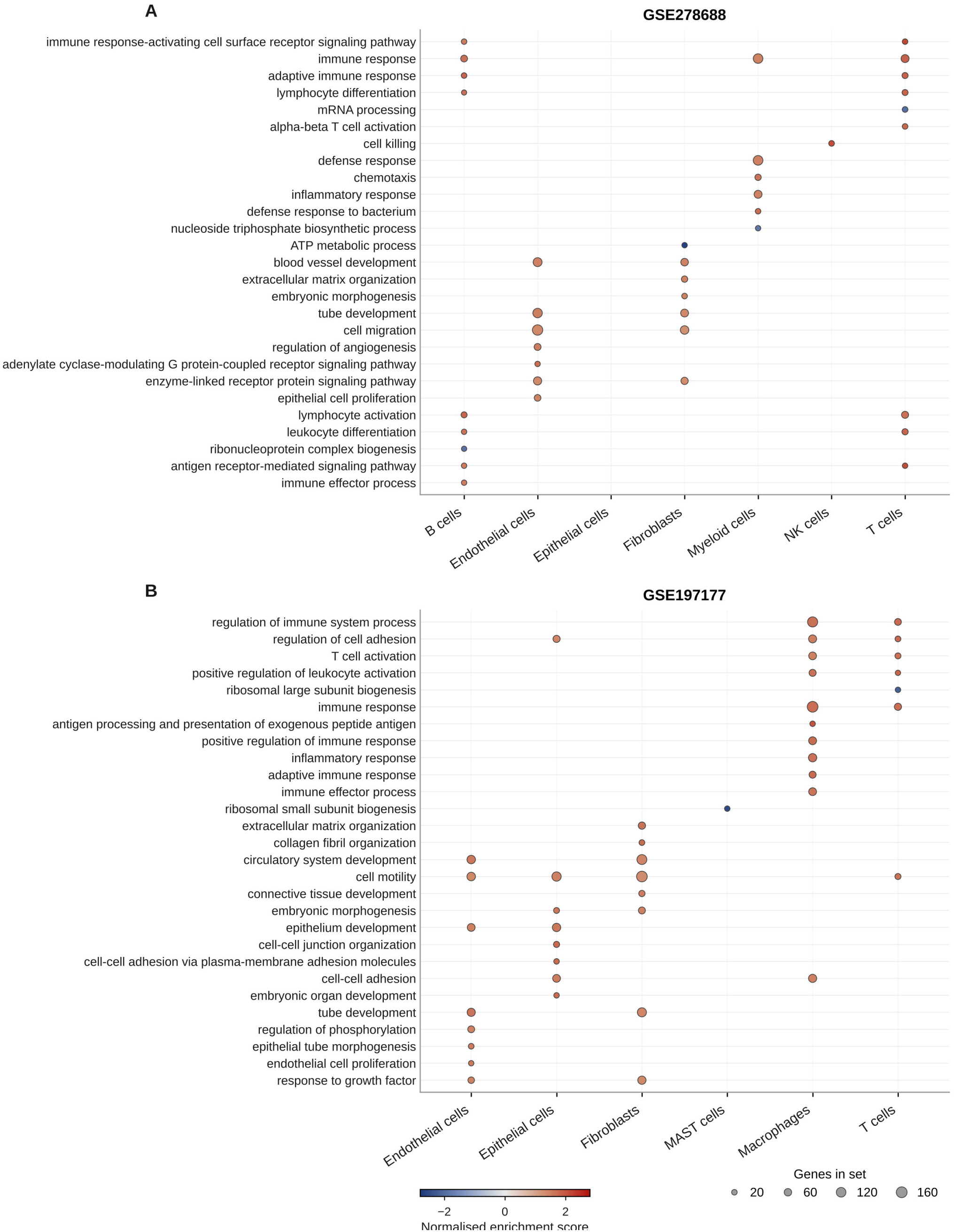
Cell-type gene set enrichment in both cohorts. (A) Top enriched Gene Ontology biological process terms for each annotated cell type in GSE278688, from gene set enrichment analysis of genes ranked by average log2 fold change relative to all other cells. (B) The corresponding analysis in GSE197177. Dot size indicates the number of genes in the set and color indicates the normalized enrichment score, red denoting enrichment and blue depletion; every term shown has a Benjamini-Hochberg-adjusted P value below 0.05. Terms were selected by restricting gene set size to 15–300 genes, removing root-level ontology terms and terms describing organ systems absent from pancreatic tissue, collapsing terms that shared at least half of their leading-edge genes, and retaining the six most significant remaining terms per cell type; each term occupies one row and is marked in every cell type in which it is significant. Enrichment results were returned for 7 of the 8 annotated populations in GSE278688, mast cells excepted, and for 6 of the 8 in GSE197177, monocytes and B cells excepted. Epithelial cells in GSE278688 returned only three terms, all of them root-level ontology categories, and so retain no term under these criteria; the populations without terms contribute to the compositional and expression analyses in figures 2 and 5. The full selection criteria, normalized enrichment scores and leading-edge membership for all terms are given in online supplemental tables S15 and S16.

**Table 1.** Compartmental assignment of VEGF ligand and receptor genes in gene set enrichment leading edges.

| **Compartment** | **Ligand genes** | **Receptor genes** | **Leading edges (n)** |
|---|---|---|---|
| GSE278688 |  |  |  |
| Myeloid cells | VEGFA | none | 12 |
| Endothelial cells | none | KDR, FLT1, NRP1, NRP2 | 48 |
| Epithelial cells | none | none | 0 |
| Fibroblasts | none | none | 0 |
| GSE197177 |  |  |  |
| Macrophages | VEGFB | NRP1 | 40 |
| Endothelial cells | none | KDR, FLT1, NRP1 | 72 |
| Epithelial cells | none | none | 0 |
| Fibroblasts | VEGFB | NRP2 | 7 |

VEGFA itself entered the leading edge of 12 terms, all myeloid and none angiogenic; mast cells returned no significantly enriched terms in GSE278688, so this statement applies to the compartments for which enrichment results were returned. Fibroblasts were also enriched for angiogenesis and blood vessel development, but with a leading edge containing no VEGF ligand or receptor gene in either cohort, comprising instead the endogenous angiogenesis inhibitors decorin^49^, pigment epithelium-derived factor^50^ and thrombospondin^51^ and the parent collagens of arresten^52^, canstatin^53^ and endostatin^54^ (online supplemental note 3). Fibroblasts therefore annotate to angiogenesis terms because they generate matrix machinery that restrains vessel formation, not because they co-produce the ligand. Per-cell signature scores were consistent (figure 4): endothelial and mast cells ranked highest for the VEGF pathway set and epithelial cells lowest, but 10 of the 27 members of BIOCARTA_VEGF_PATHWAY are eukaryotic translation initiation factors expressed by every cell^25,26^, so those scores indicate expression of pathway-associated genes rather than ligand production.

**Figure 4.**
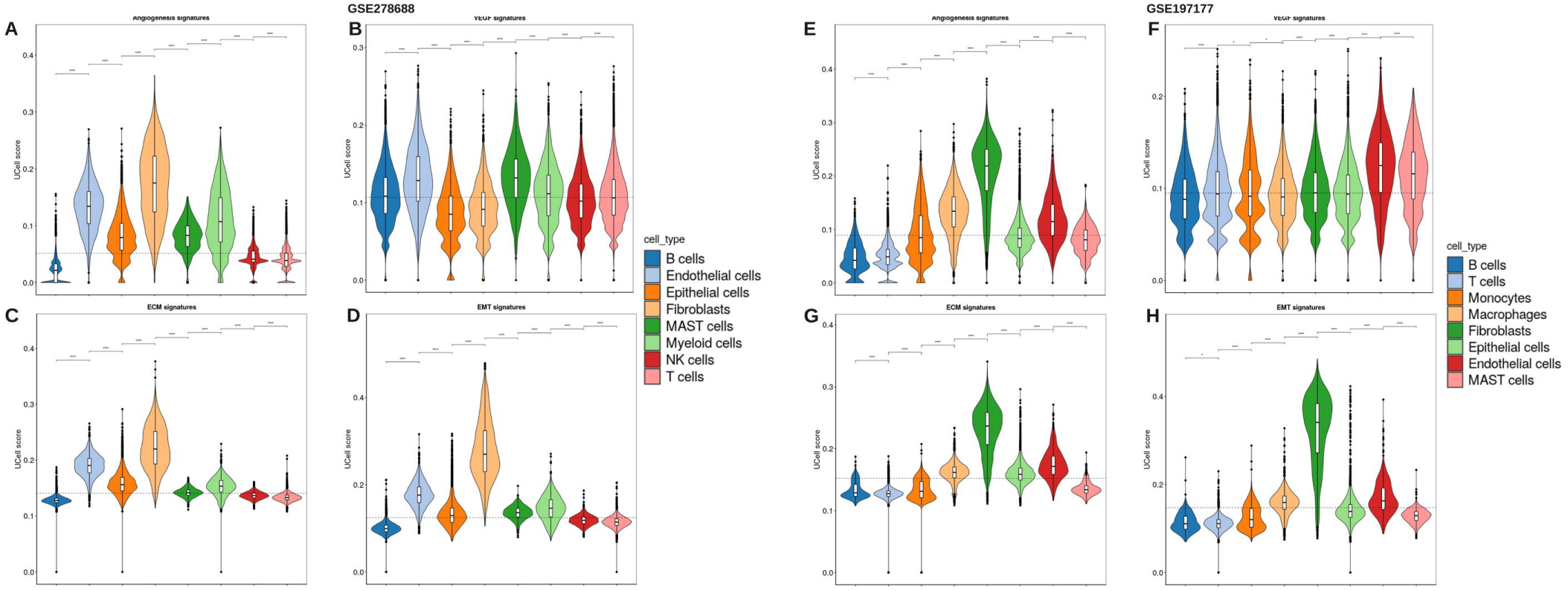
Functional gene set scores across cell types in both cohorts. Left block, GSE278688 (n = 103,934 cells); right block, GSE197177 (n = 60,559 cells). Within each block the four panels are lettered as in the source figures: A, angiogenesis; B, VEGF signaling (BIOCARTA_VEGF_PATHWAY); C, extracellular matrix organization; D, epithelial-mesenchymal transition. Violins show the distribution of per-cell UCell scores, boxes show median and interquartile range, and the dashed line indicates the dataset mean. ****P < 0.0001 between adjacent ranked groups, two-sided Kruskal-Wallis with pairwise comparison.

**Figure 5.**
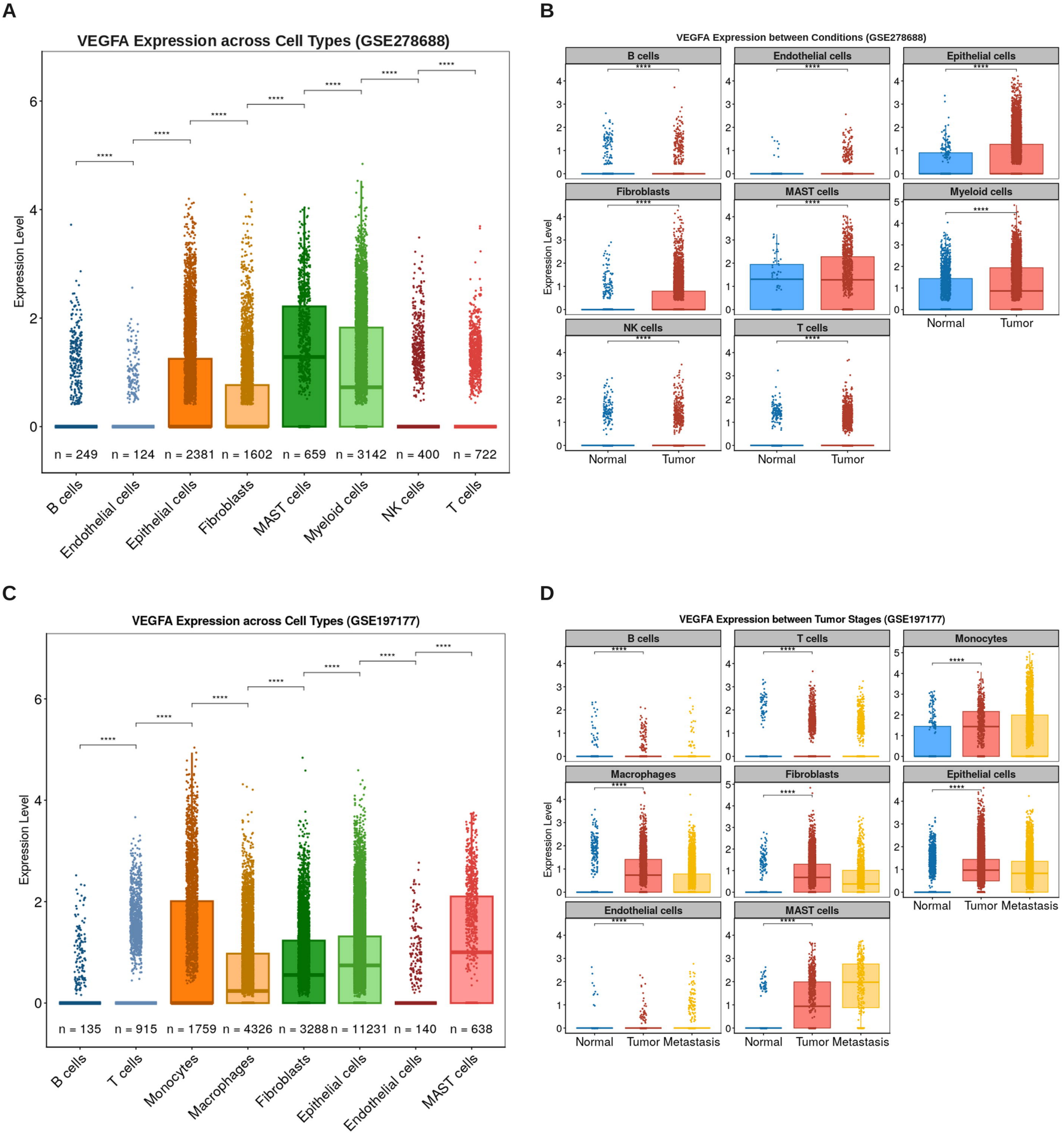
VEGFA expression across cell types and disease states in two single-cell cohorts. (A) VEGFA expression across annotated cell types in GSE278688; boxes show median and interquartile range and points are individual cells. (B) VEGFA expression in tumor versus adjacent normal tissue within each annotated cell type in GSE278688. (C) VEGFA expression across annotated cell types in GSE197177. (D) VEGFA expression across adjacent normal, primary tumor and hepatic metastasis within each annotated cell type in GSE197177. The value of n beneath each group in A and C is the number of cells in which VEGFA was detected; the total cells annotated to each type were B 17,299, endothelial 2,194, epithelial 5,889, fibroblast 4,928, mast 1,017, myeloid 5,823, NK 7,205 and T 59,579 in GSE278688; B 1,415, T 21,858, monocyte 3,825, macrophage 8,519, fibroblast 5,521, epithelial 17,469, endothelial 768 and mast 1,184 in GSE197177. Endothelial cells rank sixth of eight for ligand in both A and C, above B and T cells, while carrying the receptor-associated signatures shown in figure 9B. ****P < 0.0001, two-sided Wilcoxon rank-sum test with Benjamini-Hochberg adjustment; these comparisons treat individual cells as independent observations and are reported descriptively, see Methods.

Leading-edge membership was resolved from Entrez gene identifiers across all significantly enriched Gene Ontology biological process terms. The final column gives the number of distinct enriched terms whose leading edge contained at least one of the listed genes; a term is counted once even when several listed genes appear in it. No VEGF ligand or receptor gene entered an epithelial leading edge in either cohort.

### VEGF-A is sparsely recovered from tissue protein, as are its receptors

Across 370 specimens and 10,246 quantified protein groups, VEGF-A was identified in 155 specimens (41.9%) despite a median quantity at the 34th percentile of the proteome, whereas thrombospondin-1 (THBS1) and the remaining fibroblast leading-edge inhibitors were each detected in all 370. The VEGF receptors differed sharply in detectability (figure 9A): KDR, the principal signaling receptor for angiogenesis, was recovered from 4 of 370 specimens (1.1%), and in those 4 the endothelial marker score was elevated (P = 0.002), while FLT1 was detected in 346 (93.5%), NRP1 in 369 (99.7%) and NRP2 in 275 (74.3%). Receptor-family detectability in bulk tissue is therefore not restricted to the endothelial compartment, which is consistent with the expression of neuropilins on non-endothelial cells^27^ and narrows the compartmental claim to KDR specifically. Neither the membrane-protein class nor the rarity of endothelium accounts for the KDR figure: 14 other single-pass receptor tyrosine kinases were quantified in the same specimens at a median recovery of 89.9%, and the vessel-restricted proteins PECAM1, VWF, endoglin and CDH5 were recovered from 95% or more (online supplemental note 3). Recovery is not a measure of surface abundance, but this removes the most obvious technical explanation. Neither is the KDR result explained by where it sits in the dynamic range. Among 975 proteins quantified at an intensity within 0.25 log2 units of KDR’s, median recovery was 99.2% and KDR was the only one recovered from 4 or fewer specimens; proteins recovered from 1 to 6 specimens are typically far less abundant when seen (median log2 4.87 against 7.31 for KDR), and KDR’s weakest quantification lies 3.7-fold above the per-specimen detection floor. Proteome depth did not differ between KDR-positive and KDR-negative specimens (P = 0.46), and 335 of the 366 KDR-negative specimens were deeper than the shallowest KDR-positive one. Endothelial content alone does not account for it either: KDR-positive specimens were endothelium-rich (median 92nd percentile of endothelial score, P = 0.0016), but 53 of the 366 KDR-negative specimens had higher endothelial content than the weakest KDR-positive specimen. Unlike NRP1, which tracks endothelial content continuously (rho = 0.81) and is recovered from 99.7% of specimens, KDR is absent from almost every specimen and abundant in a few, a discontinuous rather than a graded pattern (online supplemental figure S11 and online supplemental note 3). Antibody-based evidence is concordant: in the Human Protein Atlas^55^, KDR localizes to endothelial cells with no detection in immune cells.

### Disease-associated change in VEGF-A detection is confounded with proteome depth and acquisition batch

Disease-associated change in VEGF-A detection is confounded with proteome depth and acquisition batch. Depth strongly predicted detection (odds ratio 5.19 per 1,000 additional protein groups) and histologic group is confounded with acquisition order, so VEGF-A detection contrasts involving pancreatic ductal adenocarcinoma are not reported. Within the 109 specimens acquired on a single plate (S1) in a contiguous block of injections (run order 504 to 719), VEGF-A detection rose across the IPMN sequence from 20.0% of non-diseased pancreas to 62.5% of invasive IPMN (Cochran-Armitage trend P = 0.019; table 2, figure 6), but with depth as a covariate the trend was no longer significant (odds ratio 1.39 per stage, 95% CI 0.86 to 2.25, P = 0.183), and the same null result was obtained with Firth penalized logistic regression, which corrects for the small number of invasive specimens (odds ratio 1.38, 95% CI 0.85 to 2.22, P = 0.192), and with stage entered categorically rather than as an ordered score, so we rest no conclusion on it. THBS1, quantified in every specimen and therefore analyzable as abundance rather than detection, differed between the same groups (Kruskal-Wallis P = 0.034) in a pattern that is not monotonic.

**Figure 6.**
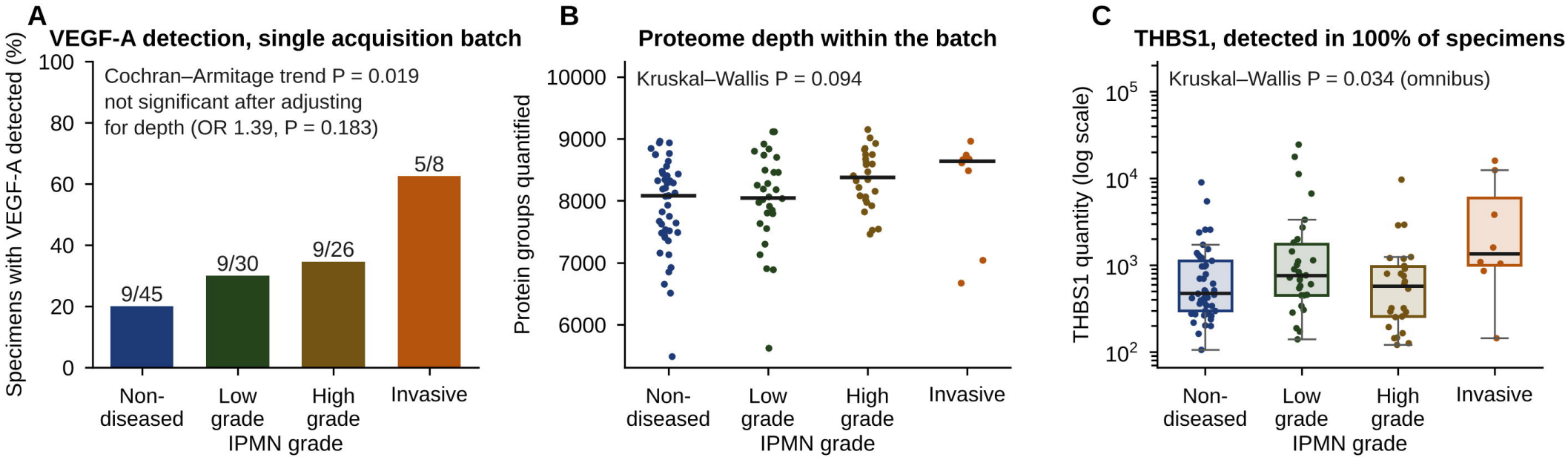
VEGF-A and thrombospondin-1 in the tissue proteome within a single acquisition batch (n = 109 specimens). (A) Proportion of specimens in which VEGF-A was detected, by histologic group; counts above each bar are detected over total. (B) Proteome depth by group, showing that groups are comparable within this acquisition window; horizontal bars are medians. (C) THBS1 quantity by group; THBS1 was detected in all specimens. Boxes show median and interquartile range, whiskers extend to 1.5 times the interquartile range, points are individual specimens. The Kruskal-Wallis test is an omnibus test of group difference and does not establish an ordered trend. IPMN, intraductal papillary mucinous neoplasm. All P values are two-sided.

**Table 2.** VEGF-A and thrombospondin-1 in the tissue proteome within a single acquisition batch (n = 109 specimens).

| **Group** | **n** | **VEGF-A detected** | **THBS1 median (IQR)** |
|---|---|---|---|
| Non-diseased pancreas | 45 | 9 (20.0%) | 469 (297-1,124) |
| IPMN, low grade | 30 | 9 (30.0%) | 762 (454-1,743) |
| IPMN, high grade | 26 | 9 (34.6%) | 576 (257-973) |
| IPMN, invasive | 8 | 5 (62.5%) | 1,352 (999-5,996) |

IPMN, intraductal papillary mucinous neoplasm. Specimens are restricted to a single plate and acquisition window within which proteome depth did not differ significantly between groups (P = 0.094). IQR, interquartile range. THBS1 was detected in 100% of specimens. Cochran-Armitage trend for VEGF-A detection P = 0.019, not significant after adjustment for proteome depth (P = 0.183); Kruskal-Wallis for THBS1 abundance P = 0.034, an omnibus test of group difference; proteome depth did not differ significantly between these four groups (P = 0.094). THBS1 and VEGF-A quantities are not compared with one another since label-free intensities are not comparable between proteins.

### VEGF-A is among the most variable proteins in the tissue proteome

Tumor-associated remodeling is bidirectional (figure 2B), and a ligand transcribed across several compartments that move in opposite directions should vary more between specimens than a protein drawn from one compartment or from none. Among specimens acquired in a single batch, VEGF-A had a between-specimen standard deviation of 1.86 on a log2 scale against 0.90 for the median protein at the same abundance, placing it at the 98.3rd percentile of abundance-adjusted dispersion across all 9,677 proteins quantified in at least 20 specimens (figure 7A and B). THBS1 ranked at the 97.3rd percentile and COL1A2, COL1A1 and COL3A1 at the 95.7th, 94.4th and 94.2nd, while annexin A2 lay at the opposite extreme at the 7.7th percentile; the ranking of VEGF-A above the collagens and annexin A2 was preserved under three alternative estimators, although its rank relative to THBS1 was not (online supplemental note 3). The pooled figure conflates case mix with within-disease variability: restricted to IPMN specimens VEGF-A falls to the 72.2nd percentile, and under a median-absolute-deviation estimator it falls to the 74.3rd percentile pooled and the 58.5th within IPMN, while annexin A2 remains in the lowest quartile throughout (3.8th to 16.1st) and THBS1 in the highest (96.9th to 99.2nd). The source of that variability differs (figure 7C): COL1A1 was closely tracked by a fibroblast marker score (Spearman rho = 0.89) and THBS1 moderately so (rho = 0.66), whereas VEGF-A was only weakly associated with a myeloid and mast score (rho = 0.39) and with an epithelial score (rho = 0.30). VEGF-A is therefore among the most variable of these proteins under every estimator and the one whose variability is least explained by any one cellular source.

**Figure 7.**
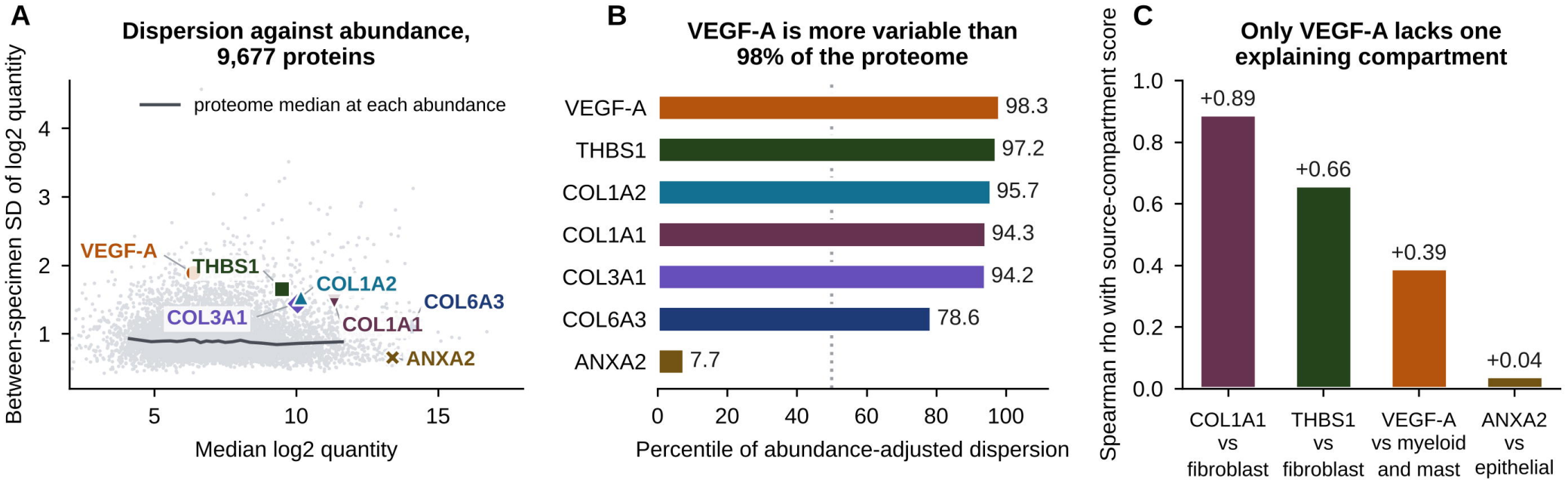
Between-patient variability of VEGF-A relative to the measured proteome. (A) Between-specimen standard deviation of log2 quantity against median log2 quantity for 9,677 proteins recovered from at least 20 specimens within a single acquisition batch; the line gives the median dispersion of the proteome at each abundance across 20 equal-count bins. (B) Percentile of abundance-adjusted dispersion for selected proteins, defined as the proportion of all included proteins with a smaller residual from the relationship in a; the dotted line marks the proteome median. (C) Spearman correlation between each protein and the marker score for its principal source compartment, computed across specimens in which that protein was recovered.

### Cyst fluid VEGF-A distinguishes serous cystic neoplasm from IPMN, but invasion is not demonstrated

These specimens and their VEGF-A concentrations were reported previously^16^ and are reanalyzed here against the four properties rather than for diagnostic discovery. Concentration differed across the eight surgical pathology groups (Kruskal-Wallis P = 1.6 x 10-14; table 3a, figure 8A), with median concentrations in SCN approximately 10- to 100-fold higher than in any other diagnosis. Performance is reported at the two previously published rule-in thresholds, with threshold-free summaries secondary (table 3b).

**Table 3.** Cyst fluid VEGF-A: distribution by surgical pathology and diagnostic performance at the published operating points (n = 163 resected specimens).

| **a, Concentration by diagnosis.** |  |  |  |  |  |
| **Diagnosis** | **n** | **Median (pg/mL)** | **Interquartile range** | **> 5,000** | **> 8,500** |
|---|---|---|---|---|---|
| Serous cystic neoplasm | 27 | 37,366 | 27,753-117,362 | 27/27 | 26/27 |
| Pseudocyst | 16 | 1,142 | 467-1,819 | 1/16 | 1/16 |
| Cystic neuroendocrine tumor | 8 | 7,306 | 5,250-10,356 | 6/8 | 4/8 |
| Solid pseudopapillary neoplasm | 3 | 348 | 322-466 | 0/3 | 0/3 |
| Mucinous cystic neoplasm | 36 | 2,218 | 543-3,450 | 6/36 | 2/36 |
| IPMN, low/moderate grade | 40 | 2,016 | 1,311-3,284 | 6/40 | 1/40 |
| IPMN, high grade | 22 | 2,738 | 1,195-3,674 | 4/22 | 2/22 |
| **Diagnosis** | **n** | **Median (pg/mL)** | **Interquartile range** | **> 5,000** | **> 8,500** |
| IPMN, invasive (malignant) | 11 | 4,153 | 2,014-6,268 | 4/11 | 2/11 |
| **b, Diagnostic performance at each threshold.** |  |  |  |  |  |
| **Contrast** | **Cut-off** | **Sensitivity (95% CI)** | **Specificity (95% CI)** | **LR+ (95% CI) / LR-** |  |
| SCN vs all other diagnoses | 8,500 | 96.3% (81.7-99.3) | 91.2% (85.2-94.9) | 10.9 (6.3-18.8) / 0.04 |  |
| SCN vs IPMN (all grades) | 8,500 | 96.3% (81.7-99.3) | 93.2% (84.9-97.0) | 14.1 (6.0-32.9) / 0.04 |  |
| SCN vs mucinous lesions | 8,500 | 96.3% (81.7-99.3) | 93.6% (87.3-96.9) | 15.0 (7.3-30.8) / 0.04 |  |
| SCN vs others, excl. cystic NET | 8,500 | 96.3% (81.7-99.3) | 93.8% (88.2-96.8) | 15.4 (7.8-30.3) / 0.04 |  |
| SCN vs all other diagnoses | 5,000 | 100% (87.5-100) | 80.1% (72.7-86.0) | 5.0 (3.6-7.1) / NE |  |
| SCN vs IPMN (all grades) | 5,000 | 100% (87.5-100) | 80.8% (70.3-88.2) | 5.2 (3.3-8.4) / NE |  |
| Invasive vs non-invasive IPMN | 8,500 | 18.2% (5.1-47.7) | 95.2% (86.7-98.3) | 3.8 (0.7-20.0) / 0.86 |  |
| Invasive vs non-invasive IPMN | 5,000 | 36.4% (15.2-64.6) | 83.9% (72.8-91.0) | 2.3 (0.9-5.9) / 0.76 |  |

**Figure 8.**
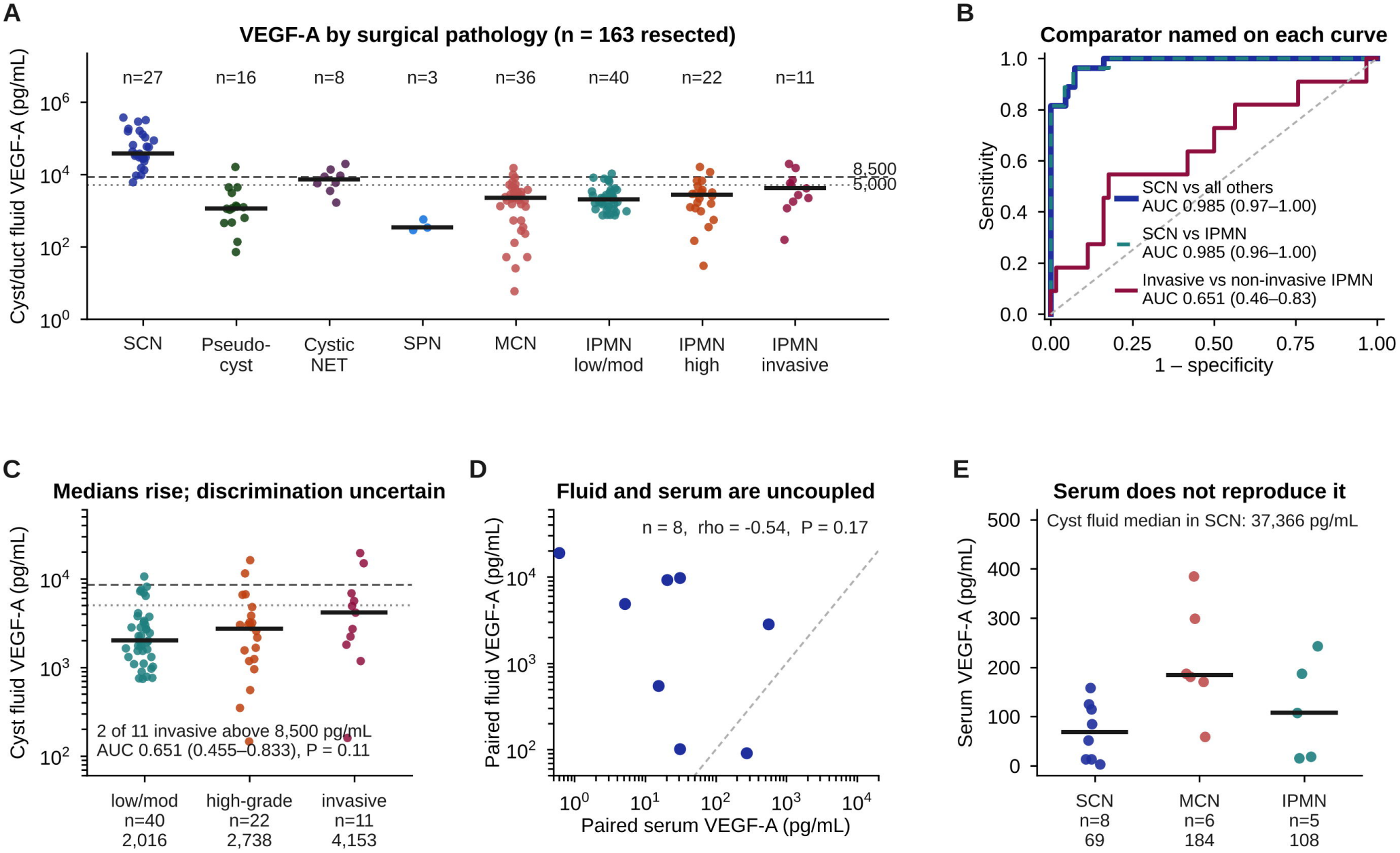
Secreted VEGF-A in pancreatic cyst fluid and serum. (A) VEGF-A concentration by surgical pathology in 163 resected cyst and duct fluid specimens; horizontal bars are medians, and the dashed and dotted lines mark the 8,500 and 5,000 pg/mL thresholds. (B) Receiver operating characteristic curves with the comparator group named for each; areas under the curve are given with bootstrap 95% confidence intervals. (C) VEGF-A by IPMN grade with group medians beneath each label; 2 of 11 invasive lesions exceeded 8,500 pg/mL and the area under the curve for invasive against non-invasive IPMN was 0.651 (0.455-0.833, P = 0.11), so the degree of discrimination is uncertain. These are cross-sectional data describing invasion at resection and do not address prediction of future progression. (D) Paired cyst fluid and serum concentrations in the 8 patients with both measurements. (E) Serum VEGF-A by diagnosis with group medians beneath each label. IPMN, intraductal papillary mucinous neoplasm; MCN, mucinous cystic neoplasm; SCN, serous cystic neoplasm; SPN, solid pseudopapillary neoplasm.

**Figure 9.**
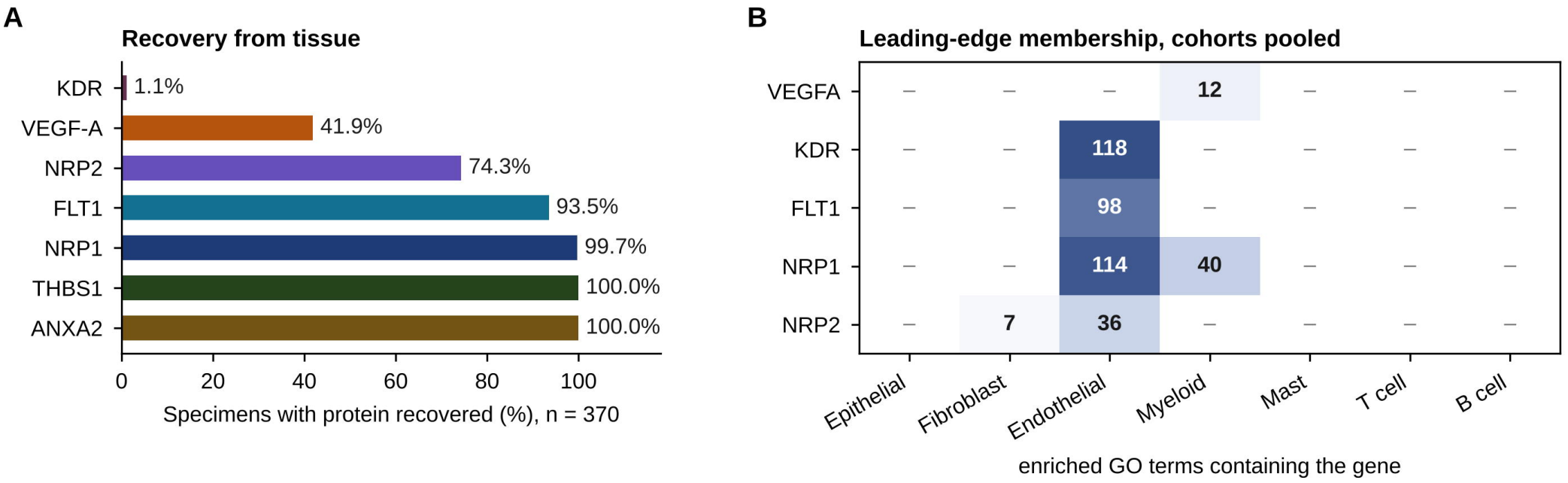
Receptor availability and compartmental assignment of the VEGF axis. (A) Proportion of 370 pancreatic tissue specimens from which each protein was recovered by data-independent acquisition proteomics. KDR, the receptor a vascular-targeted strategy would aim at, is recovered from 1.1%; FLT1 and NRP1 are near-universal and therefore non-selective; annexin A2 and thrombospondin-1 are recovered from every specimen. (B) Number of enriched Gene Ontology biological process terms whose leading edge contains each VEGF-axis gene, by annotated cell type, pooled across the two single-cell cohorts. A dash indicates no enriched term containing that gene in that compartment. No receptor appears in an epithelial or lymphoid compartment; VEGFA appears only in myeloid terms.

**Figure 10.**
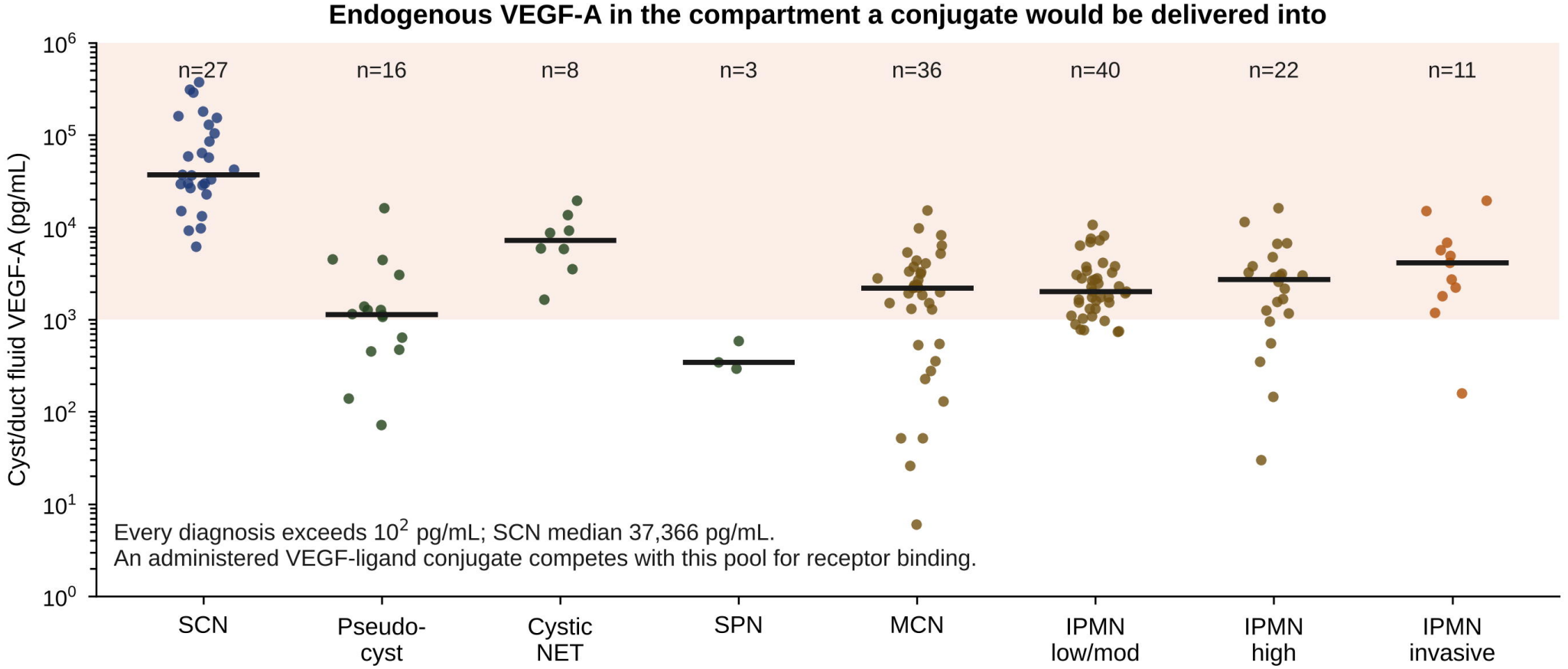
Endogenous VEGF-A in pancreatic cyst and duct fluid (n = 163 resected specimens). Points are individual specimens and horizontal bars are group medians; the axis is logarithmic. Every diagnostic group exceeds 100 pg/mL and serous cystic neoplasm has a median of 37,366 pg/mL. These concentrations are present in the compartment into which a ligand-directed conjugate would be delivered and would compete with it for receptor binding. IPMN, intraductal papillary mucinous neoplasm; MCN, mucinous cystic neoplasm; SCN, serous cystic neoplasm; SPN, solid pseudopapillary neoplasm. These specimens were previously reported in J Am Coll Surg 2021; 233:426-434 and are reanalyzed here for a different purpose.

At 8,500 pg/mL, VEGF-A identified SCN against all other diagnoses with a sensitivity of 96.3% (95% CI 81.7 to 99.3; 26 of 27) and a specificity of 91.2% (85.2 to 94.9). In the clinically decisive contrast of SCN against IPMN, the lesions imaging most often cannot separate, sensitivity was 96.3% (81.7 to 99.3) and specificity 93.2% (84.9 to 97.0), with 5 of 73 IPMN above the threshold, a positive likelihood ratio of 14.1 (6.0 to 32.9) and a negative likelihood ratio of 0.04 (0.01 to 0.27). At 5,000 pg/mL all 27 SCN exceeded the threshold, a sensitivity of 100% (87.5 to 100), at a specificity of 80.8% (70.3 to 88.2). Neither threshold excludes either diagnosis.

Two qualifications constrain that use. Cystic neuroendocrine tumor must be excluded independently, since 4 of 8 exceeded 8,500 pg/mL, and with those lesions excluded specificity returns to 93.8% (88.2 to 96.8) at unchanged sensitivity, so the difference from the 97% reported for VEGF-A alone at the same threshold in the original 87-patient series^14^, a series nested within the later 149-patient cohort^15^, is attributable to case mix rather than to assay performance. More consequentially, the residual IPMN above the rule-in threshold are not uniformly benign, 2 of the 5 exceeding it being invasive. Specimens exceeding 8,500 pg/mL also had a median pancreatic fluid amylase of 238 U/L against 4,434 U/L for those below (P = 0.021), consistent with accumulation of a secreted protein in non-communicating cavities (online supplemental table S18). At the thresholds established for SCN classification^14,15^, cyst fluid VEGF-A had poor sensitivity for invasive IPMN: 18.2% (5.1 to 47.7) at 8,500 pg/mL and 36.4% (15.2 to 64.6) at 5,000 pg/mL, detecting 2 of 11 and 4 of 11 invasive lesions. Medians rose across grade, from 2,016 pg/mL in low or moderate grade IPMN to 2,738 in high grade and 4,153 in invasive disease, but the area under the curve for invasive against non-invasive IPMN was 0.651 (bootstrap 95% CI 0.455 to 0.833; P = 0.11) and for high-grade or invasive against low or moderate grade 0.564 (0.428 to 0.702; P = 0.35) (figure 8C); both intervals include 0.5, so no discrimination is demonstrated.

Serum did not reproduce the fluid signal: concentrations were approximately 500-fold lower than paired cyst fluid, with medians of 69 pg/mL in SCN, 184 in mucinous cystic neoplasm and 108 in IPMN against a cyst fluid median of 37,366 pg/mL in SCN (figure 8E), and in the 8 patients with both measurements fluid and serum were uncoupled (rho = -0.54, P = 0.17; figure 8D). For this analyte the informative compartment is the fluid adjacent to the lesion rather than the blood. In the separate surveillance cohort, the 23 of 30 patients classified as SCN by a composite prediction all exceeded 5,000 pg/mL against 1 of 7 not so classified; this cannot be read as validation, because VEGF-A is one component of that score.

CI, confidence interval; IPMN, intraductal papillary mucinous neoplasm; LR, likelihood ratio; NE, not estimable; NET, neuroendocrine tumor; SCN, serous cystic neoplasm. In a, the final two columns give the number of specimens exceeding each previously published threshold: Kruskal-Wallis across all groups P = 1.6 x 10-14, two-sided. In b, confidence intervals are Wilson score intervals and likelihood ratios are given in preference to predictive values, since they do not depend on the composition of this surgical cohort. The final two rows give performance for malignancy rather than for SCN.

### Evaluation against four requirements for receptor-targeted delivery

Table 4 maps each of the four requirements to the measurements that bear on it and names the measurement that would convert the present inference into a go or no-go decision. Each property is addressed by a different platform, and none is settled by a single dataset.

**Table 4.**
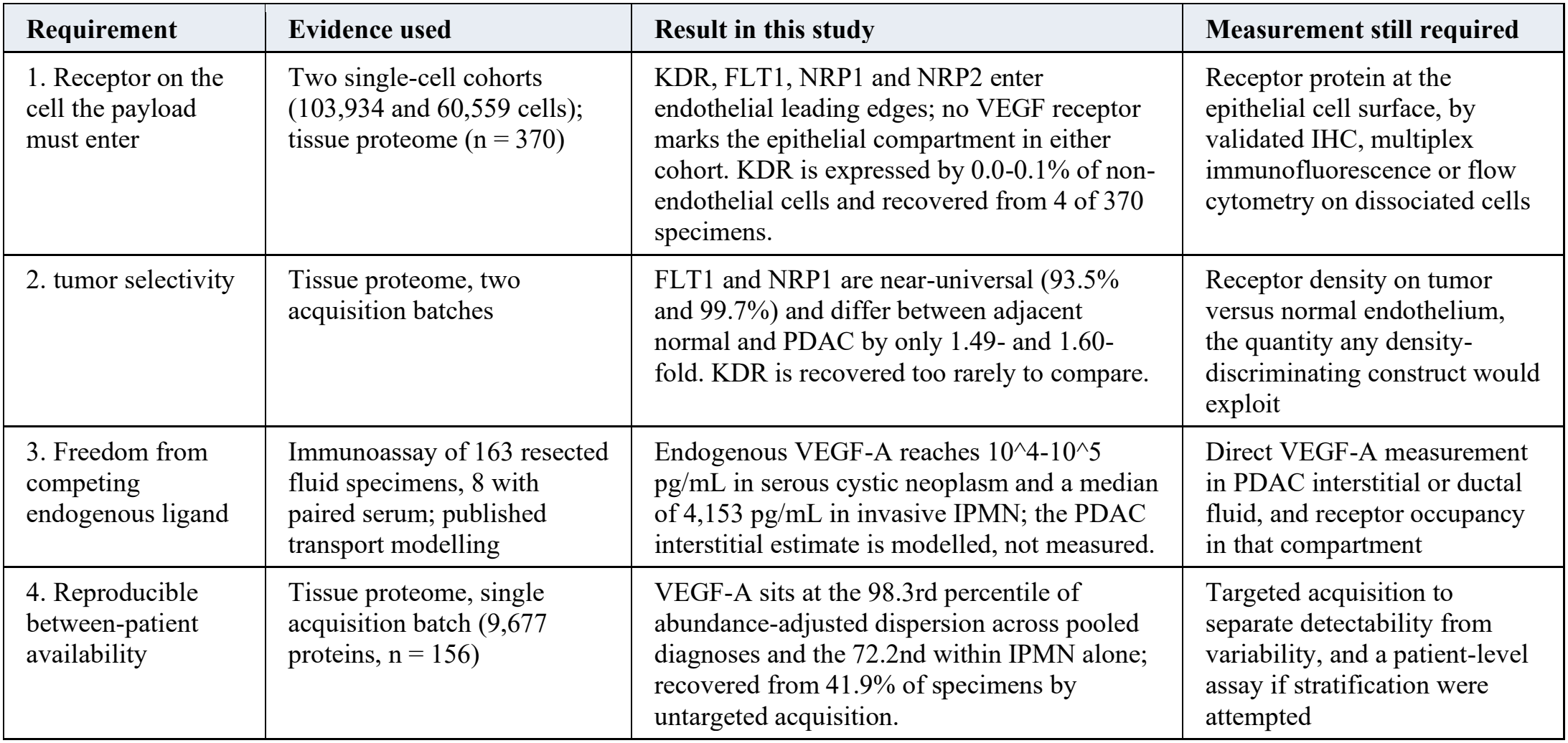
Mapping of the four receptor-directed delivery requirements to the datasets that address them. Results are those reported above; the final column names the measurement that would convert the present inference into a go or no-go decision for each property.

#### A receptor on the cell the payload must enter

The receptors mark the vascular endothelium and, for NRP1, macrophages, and none entered an epithelial or lymphoid leading edge in either cohort. A conjugate directed at them would be taken up by host vasculature, which is present in every organ. The reason is not incidental to this tumor: VEGF-A is a paracrine angiogenic ligand whose receptors are principally expressed by endothelium^25,26^, and no change of construct alters which cell type bears the receptor.

#### A receptor that distinguishes tumor from normal tissue

The selective receptor is rare and the abundant receptors are not compartment-restricted. Bulk recoverability speaks to presence rather than to surface density, so what follows bears on selectivity by presence or absence, not on receptor density on tumor endothelium relative to normal endothelium, which table 4 lists as the measurement still required. FLT1 and NRP1 differ in abundance between adjacent normal tissue and carcinoma by only 1.49- and 1.60-fold, both replicating across acquisition batches, a margin far below what receptor-directed delivery requires, while KDR is effectively unrecoverable from bulk tissue. The neuropilins are multifunctional co-receptors constitutively expressed across many tissues, so their abundance is unrelated to whether a tumor is present; KDR is restricted to an endothelium that is a minority compartment in this disease, about 2% and 1% of each single-cell cohort, and one compressed by the interstitial pressure of a desmoplastic stroma^9–13^. NRP1 tracked endothelial content closely (rho = 0.81) whereas FLT1 and NRP2 did so only weakly (rho = 0.40 for each), indistinguishably from the non-endothelial controls EGFR and annexin A2.

#### An administered ligand not outcompeted by the endogenous pool

The delivery compartment already contains the ligand in large excess, and because paired serum is approximately 500-fold lower and uncoupled from fluid, that pool is co-located with the receptor a systemically administered conjugate must engage. The relevant quantity for targeting is the pool in malignant disease, which three sources bound: invasive IPMN in this cohort at a median of 4,153 pg/mL, pancreatic fluid from pancreatic ductal adenocarcinoma in the earlier series from these specimens at approximately 1,950 pg/mL^14^, and modelling of VEGF transport predicting free interstitial ligand of approximately 585 to 1,125 pg/mL^56^. That is a weaker version of the same obstacle rather than its absence; we did not measure interstitial fluid in these patients. VEGF-A is a secreted protein that accumulates where clearance is slow, which is what a cyst cavity or a poorly perfused tumor interstitium provides, so a ligand chosen because it is abundant in the target tissue is, for the same reason, a ligand that must compete with that abundance on arrival.

#### Target availability reproducible enough to dose against

VEGF-A sits at the 98.3rd percentile of abundance-adjusted between-patient variability pooled across diagnoses and is recovered from 41.9% of specimens. The recovery figure is a detectability limit that targeted acquisition would address; the variability is not. How decisively this requirement fails depends on the stratum and estimator, since within IPMN alone and under a robust estimator VEGF-A is closer to the middle of the distribution, so we state the requirement as unmet for a pooled surgical population rather than as a uniform property of the analyte. The contrast with annexin A2 at the 7.7th percentile, recovered from every specimen, shows that this is a property of VEGF-A in this tissue rather than of secreted proteins in general or of the measurement platform.

Applying the same four properties to annexin A2, a candidate ligand under separate evaluation in our group, it meets the reproducibility requirement, and meets the selectivity requirement only in the weak sense that it is reliably measurable; the receptor-location and competition requirements are not addressed by any measurement reported here and remain open. The comparison establishes that the failures identified for VEGF-A are specific to that ligand in this tissue and are not artefacts of the criteria or of the measurement platforms.

## Discussion

VEGF-A is an accurate diagnostic analyte in pancreatic cystic disease and an unsuitable targeting ligand in pancreatic cancer, and the two conclusions rest on the same measurements. The reasons it fails as a target are specific: the receptors do not mark the malignant cell; the receptor that would confer selectivity is recovered from 1% of specimens while the receptors that are reliably recovered are present in essentially all tissue and therefore confer none; the delivery compartment contains the endogenous ligand in excess; and the target is among the least reproducible proteins in the measured proteome between patients. None of these is addressed by increasing affinity, changing the linker or raising the dose, because none is a property of the construct.

The distinction between an inactive target and an inaccessible one matters for how the result generalizes. Vascular-targeted approaches are established in well-perfused tumors, and nothing here argues against them in those settings. What makes pancreatic ductal adenocarcinoma unsuitable is specific to this tissue: the vasculature that carries the receptors is sparse and compressed by interstitial pressure^9–13^, and the stromal leading edges reported here are independently enriched for endogenous angiogenesis inhibitors. A strategy that depends on abundant, accessible, receptor-bearing endothelium is being applied to the tumor type with least of it.

The same features offer an interpretation of the therapeutic trial record, though we did not test causation and do not claim it. A pathway whose signaling receptor is scarce in the tissue, whose ligand is supplied from several host compartments rather than the epithelial compartment, and whose stromal context already expresses inhibitors is not an obvious rate-limiting target. The published immunological evidence runs in the direction of benefit rather than harm^57–61^, so the absence of an overall survival benefit despite that predicted advantage is informative about the pathway rather than about the drugs. The vascular normalization framework offers a reading of anti-angiogenic effect that does not depend on destroying vessels^62–64^, but it too presumes a vasculature abundant enough to normalize.

Two features of VEGF-A biology account for the pattern reported here. Transcription is induced by hypoxia through the HIF system^65–67^, and a desmoplastic, poorly perfused pancreas supplies that stimulus to several compartments at once, which is what the broad, zero-inflated expression across epithelium, fibroblasts, myeloid and mast cells looks like. In serous cystic neoplasm the same axis is engaged constitutively, since these lesions carry biallelic inactivation of VHL^68,69^ and loss of VHL prevents oxygen-dependent degradation of HIF-alpha^70–73^, so the ligand is produced irrespective of oxygen tension. That mechanism accounts for the size of the diagnostic signal, cyst fluid concentrations in SCN exceeding every other diagnosis by one to two orders of magnitude, and it underlines that the measurement reports lesion biology rather than tumor burden. IPMN, by contrast, reaches invasive carcinoma through stepwise accumulation of genetic alterations^74–76^, and the clinical problem there is identifying that transition rather than detecting the lesion.

For practice, these data define a narrow indication. Cyst fluid VEGF-A contributes to distinguishing SCN from IPMN, the differential that imaging most often cannot resolve and in which the consequence of error is a pancreatectomy the patient did not need, provided a cystic neuroendocrine tumor has been excluded by other means. It contributes little to the detection of malignancy: 2 of 11 invasive IPMN exceeded the rule-in threshold, and no discrimination for invasion is demonstrated. Several limitations bear on interpretation. We did not reanalyze the published single-cell and proteogenomic surveys of pancreatic ductal adenocarcinoma^77–81^, which use different dissociation and annotation pipelines, nor did we apply ligand-receptor inference frameworks^82,83^, which assign communication probabilities from co-expression rather than measuring receptor protein. Mass-spectrometry recovery is not a measure of receptor protein at the cell surface, and leading-edge membership is a ranking rather than a measurement; both establish compartmental assignment rather than excluding low-level expression, and spatial confirmation by immunohistochemistry or multiplex immunofluorescence in these specimens has not been performed, although antibody-based localization of KDR to endothelium in independent cohorts is concordant^55^. The measurement that would settle the question for KDR directly is targeted acquisition by parallel or selected reaction monitoring with membrane enrichment. Neither single-cell cohort contains SCN; in GSE197177 the adjacent normal group comprises a single specimen, so condition-level statements in that cohort are reported for completeness only (online supplemental note 1); the three platforms were applied to separate patient groups, so the integration is conceptual rather than within-subject; histologic group is confounded with acquisition batch in the tissue proteome; and the resected cohort is enriched for lesions selected for operation. Finally, nothing here is isoform-resolved: three-prime-biased single-cell chemistry cannot resolve VEGF-A splice variants, the proteomic search space contained only the canonical sequence, and sandwich immunoassay sums isoforms of differing compartmental behavior and, for the exon 8a and 8b families, of opposing angiogenic activity^84–87^; isoform-specific expression in the pancreas and in pancreatic cystic lesions has been described separately^88^. A fuller account of the underlying biology is given in online supplemental note 4, and further limitations in online supplemental note 5.

Detection and targeting are separable properties of the same molecule, and performing well in the first role predicts nothing about the second. The four properties applied here can be tested against existing data before any construct is built, and we suggest they be applied to candidate ligands at that stage.

## Supporting information

VEGF_Supplementary_Information.

VEGF_Supplementary_Tables

## Data Availability

Single-cell data are publicly available from the Gene Expression Omnibus under accessions GSE278694 and GSE197177. Proteomic data are available from John Hopkins University. Source data for the immunoassay cohorts are available from the corresponding author on reasonable request, subject to institutional data-sharing agreements.

## Acknowledgements

The authors thank Dr Ralph Hruban and Yuefan Wang for their insightful feedback and for providing the proteomic data used in this study.

## Contributors

P.-U.N.-H. and D.T.P. performed the single-cell analyses, contributed to original writing. V.I. analyzed data and advised on statistical methodology and interpretation, contributed to original writing, review and editing. M.L.F. contributed to writing, review and editing. M.T.Y. and R.A.C. contributed the ELISA data and to interpretation. C.M.S. supervised the work, provided the specimen series and clinical data, and contributed to funding acquisition. T.T.T. was responsible for conceptualization, project administration and funding acquisition, designed the study, performed analyses, and wrote the original draft and finalized the manuscript. All authors reviewed and approved the final manuscript. T.T.T. is the guarantor and accepts full responsibility for the work, had access to the data, and controlled the decision to publish.

## Patient and public involvement

Patients and the public were not involved in the design, conduct, reporting, or dissemination plans of this research. The study analyzed archived specimens collected under an institutional tissue and fluid bank protocol together with publicly available sequencing data.

## Patient consent for publication

Not applicable.

## Ethics approval

Collection and analysis of pancreatic cyst fluid, duct fluid, serum and tissue specimens were approved by the Indiana University Institutional Review Board, IRB Protocol #1011003217 - IU Pancreatic Lesion Tissue/Fluid Bank and IRB Protocol #1011003212 - IU Pancreatic Lesion Database with written informed consent obtained from all participants. Publicly available single-cell datasets were obtained from the Gene Expression Omnibus and required no additional approval.

## Provenance and peer review

Not commissioned, externally peer reviewed.

## Data availability statement

Single-cell data are publicly available from the Gene Expression Omnibus under accessions GSE278688 (SubSeries of SuperSeries GSE278694) and GSE197177. Proteomic data are available from Johns Hopkins University. Source data for the immunoassay cohorts are available from the corresponding author on reasonable request. The 163 resected cyst and duct fluid specimens are the series reported previously in J Am Coll Surg 2021; 233:426-434; the 370-specimen tissue proteome and the two single-cell cohorts are shared with a companion manuscript from this group, currently under review, which addresses cell-type-resolved biomarker panels in pancreatic neoplasia and is provided with this submission.

## Supplemental material

online supplemental figures S1–S10, online supplemental tables S1–S18 and online supplemental notes 1–5 are provided as a single online supplementary file.

