## Supplementary material for "From Single-Cell Transcriptome to Secreted Protein: A Multi-Platform Evaluation of VEGF-A as a Diagnostic Analyte and as a Therapeutic Target in Pancreatic Neoplasia": VEGF_Supplementary_Information.


#### Contents


Supplementary Figures S1–S10. Quality control, feature selection and integration diagnostics for the two single-cell cohorts. Presented in full in this document.

Supplementary Tables S1–S17. Analysis output for the two single-cell cohorts. Legends are given in this document; the data are supplied as the accompanying workbook VEGF_Supplementary_Tables.xlsx, one sheet per table.

Supplementary Table S18. Association of cyst fluid VEGF-A with patient and lesion characteristics. Presented in full in this document.

Supplementary Note 1. Structure of the condition comparison in GSE197177.

Supplementary Note 2. Expanded methods.

Supplementary Note 3. Supporting analyses: receptor-class recovery, fibroblast leading-edge membership, dispersion sensitivity and proteome principal-component structure.

Supplementary Note 4. Extended discussion of the underlying biology.

Supplementary Note 5. Further limitations.

### Supplementary Figures

#### Supplementary Figure S1

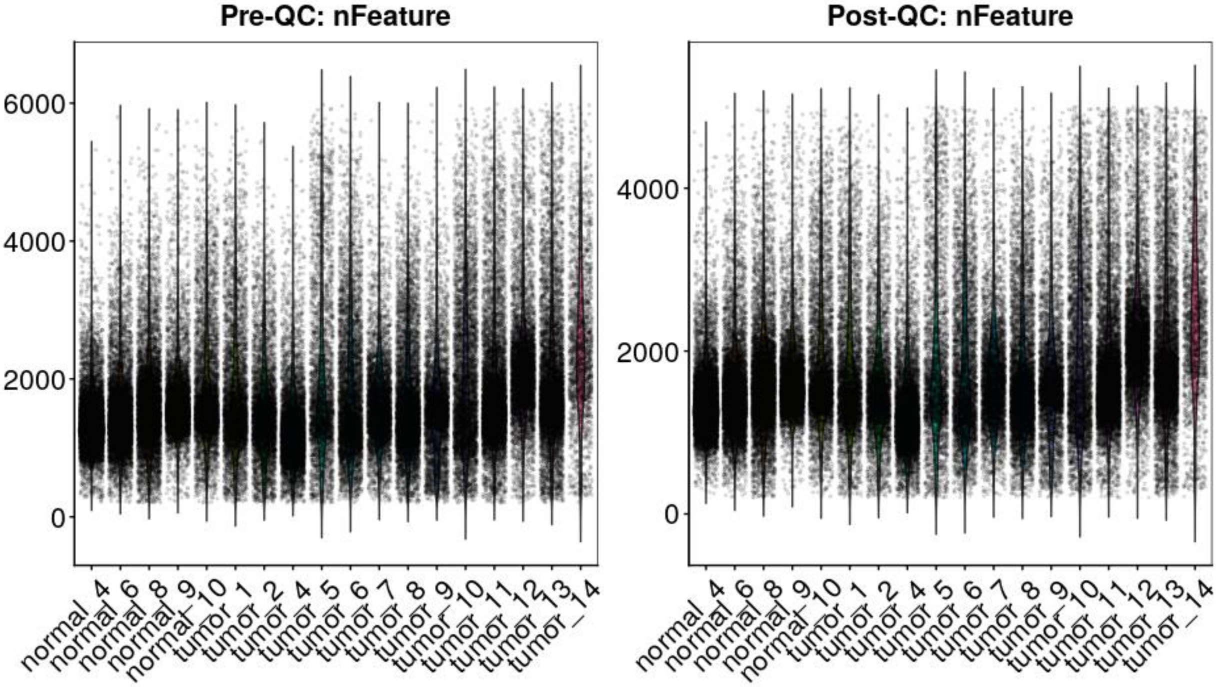


Supplementary Figure S1. GSE278688 (SubSeries of SuperSeries GSE278694): genes detected per cell, before and after quality-control filtering. Each point is one cell; the vertical spread within a sample shows the per-cell distribution of detected features. Filtering removes the low-complexity tail and the extreme high-feature cells consistent with multiplets, leaving a comparable distribution across all 18 specimens (5 adjacent normal, 13 primary tumour) and no specimen that contributes only poor-quality cells.

### Supplementary Figure S2

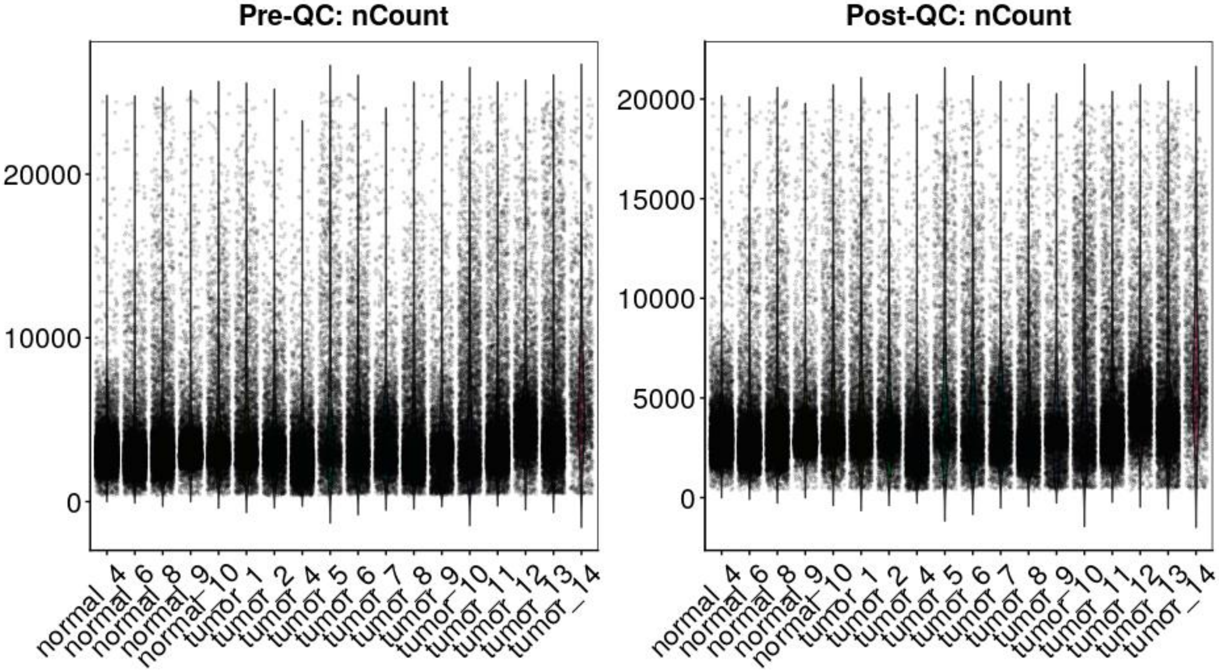


Supplementary Figure S2. GSE278688: total UMI counts per cell, before and after filtering. The post-filter distributions are centred at comparable depth across specimens, indicating that no single specimen dominates sequencing depth and that the cell-type proportions reported in Supplementary Tables S4 and S6 are not driven by a depth artefact in one specimen.

### Supplementary Figure S3

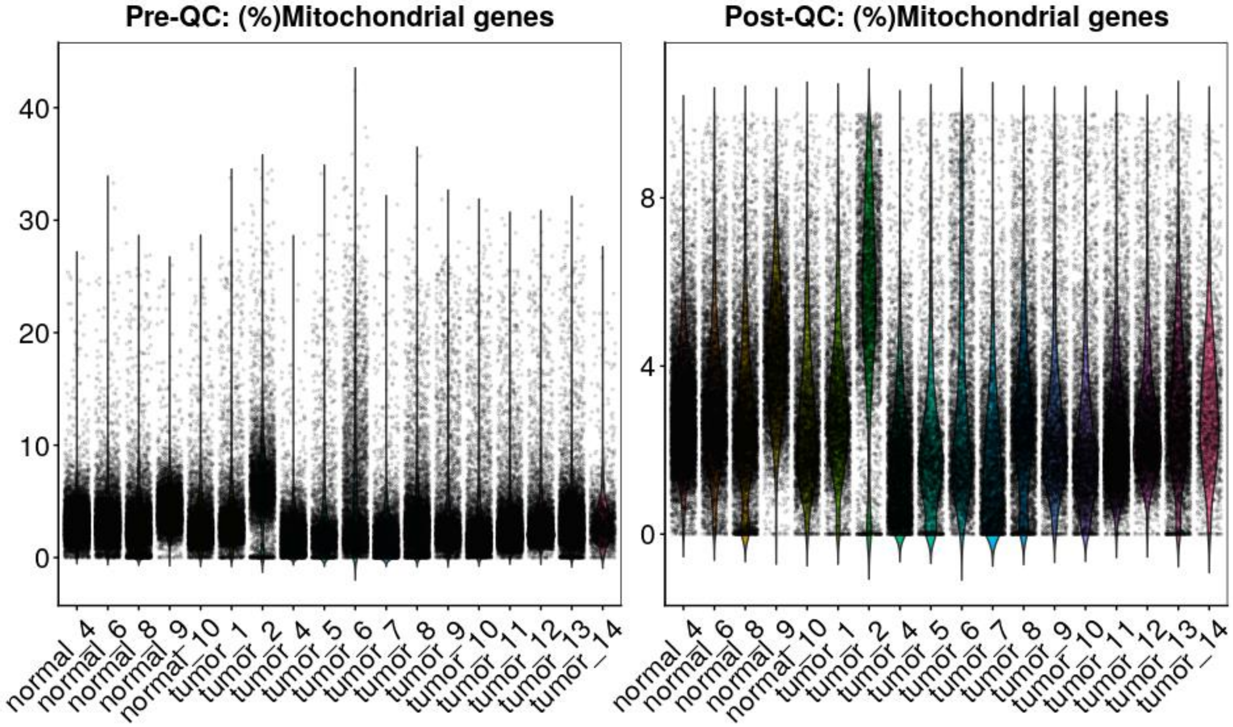


Supplementary Figure S3. GSE278688: percentage of reads mapping to mitochondrial genes per cell, before and after filtering. Unfiltered cells extend above 40% mitochondrial content; after filtering the retained cells fall within a low and uniform range across all specimens, indicating that stressed and dying cells have been excluded. Note the change in the vertical scale between the two panels.

### Supplementary Figure S4

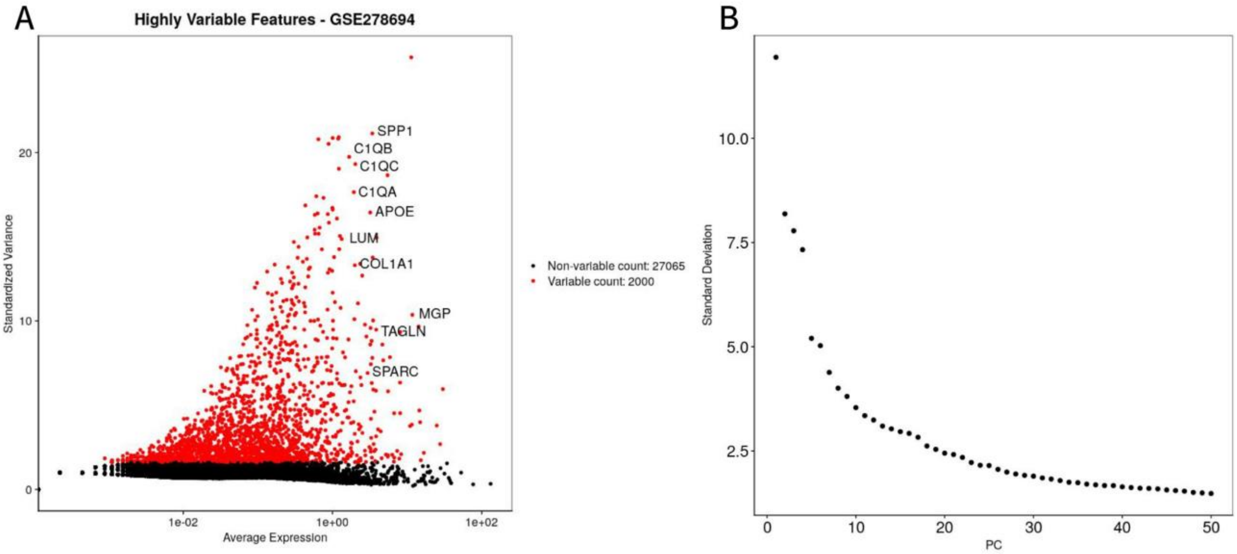


Supplementary Figure S4. GSE278688: feature selection and dimensionality. (A) Mean–variance relationship for all genes; the 2,000 features selected as highly variable are shown in red against 27,065 non-variable genes, with the most variable genes labelled. The top-ranked features are the expected myeloid (SPP1, C1QA, C1QB, C1QC, APOE) and stromal (LUM, COL1A1, SPARC, MGP, TAGLN) programmes, indicating that the selected feature space captures biological rather than technical structure. (B) Standard deviation of each of the first 50 principal components; the curve flattens by approximately PC 30, supporting the number of components carried into neighbour-graph construction and clustering.

### Supplementary Figure S5

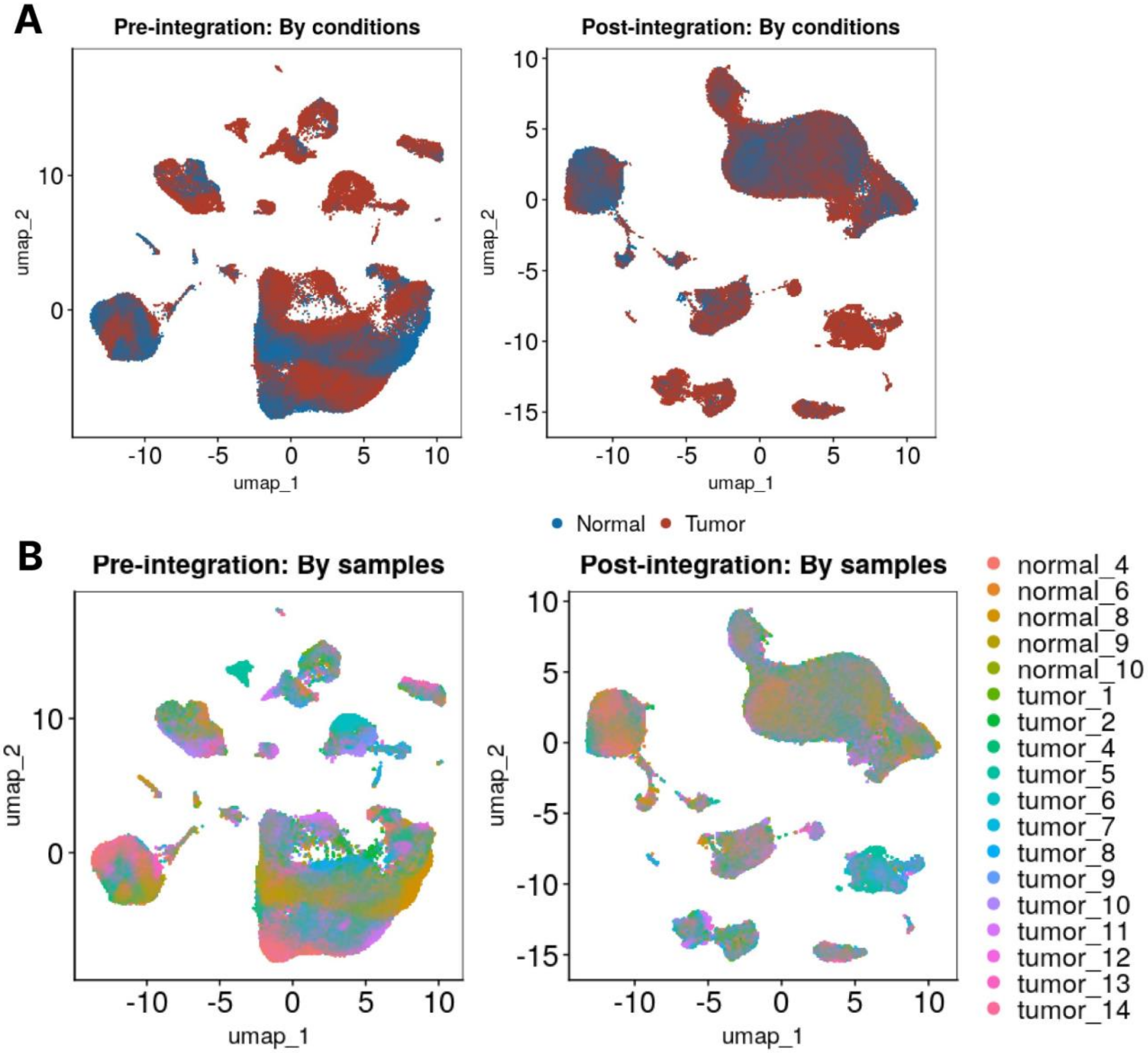


Supplementary Figure S5. GSE278688: effect of integration. UMAP embeddings before (left) and after (right) integration, coloured by condition (A) and by specimen of origin (B). Before integration, several clusters are occupied almost exclusively by tumour cells and, in the specimen-level view, by individual specimens. After integration, adjacent normal and tumour cells co-occupy shared clusters and each cluster draws cells from multiple specimens, while clusters that remain condition-restricted are retained rather than forced together. Cell-type assignment and all VEGFA comparisons in this cohort were made on the integrated embedding.

### Supplementary Figure S6

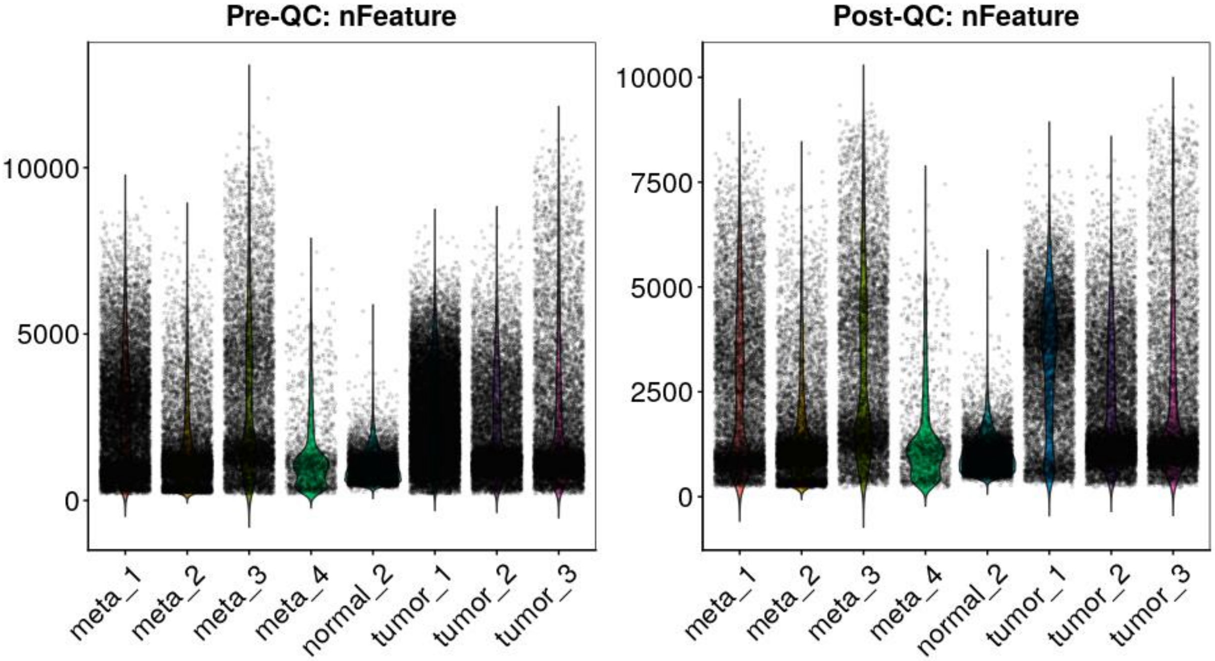


Supplementary Figure S6. GSE197177: genes detected per cell, before and after filtering. Each point is one cell across the 8 specimens from 4 patients (1 adjacent normal, 3 primary tumour, 4 hepatic metastasis). The unfiltered matrices contain cells with very high feature counts; after filtering the retained distributions are comparable across specimens.

### Supplementary Figure S7

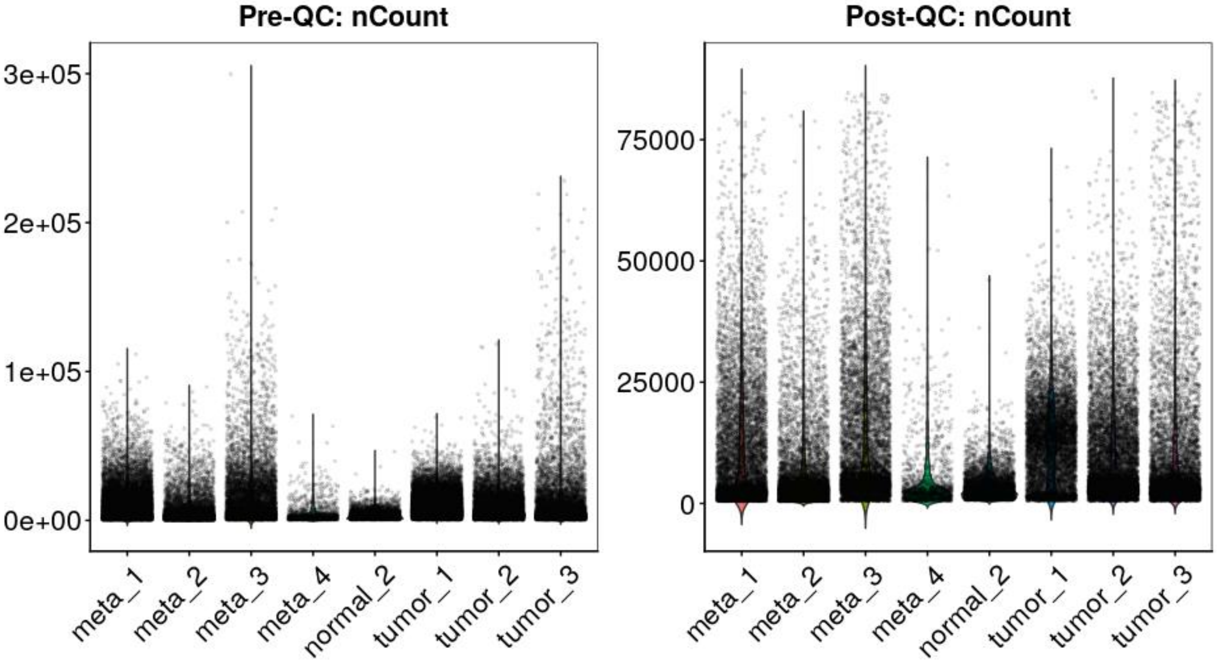



Supplementary Figure S7. GSE197177: total UMI counts per cell, before and after filtering. Unfiltered counts extend above $3 \times 10^5$ per cell; filtering removes this tail and leaves depth distributions that are comparable across the eight specimens. Note the change in the vertical scale between panels.

### Supplementary Figure S8

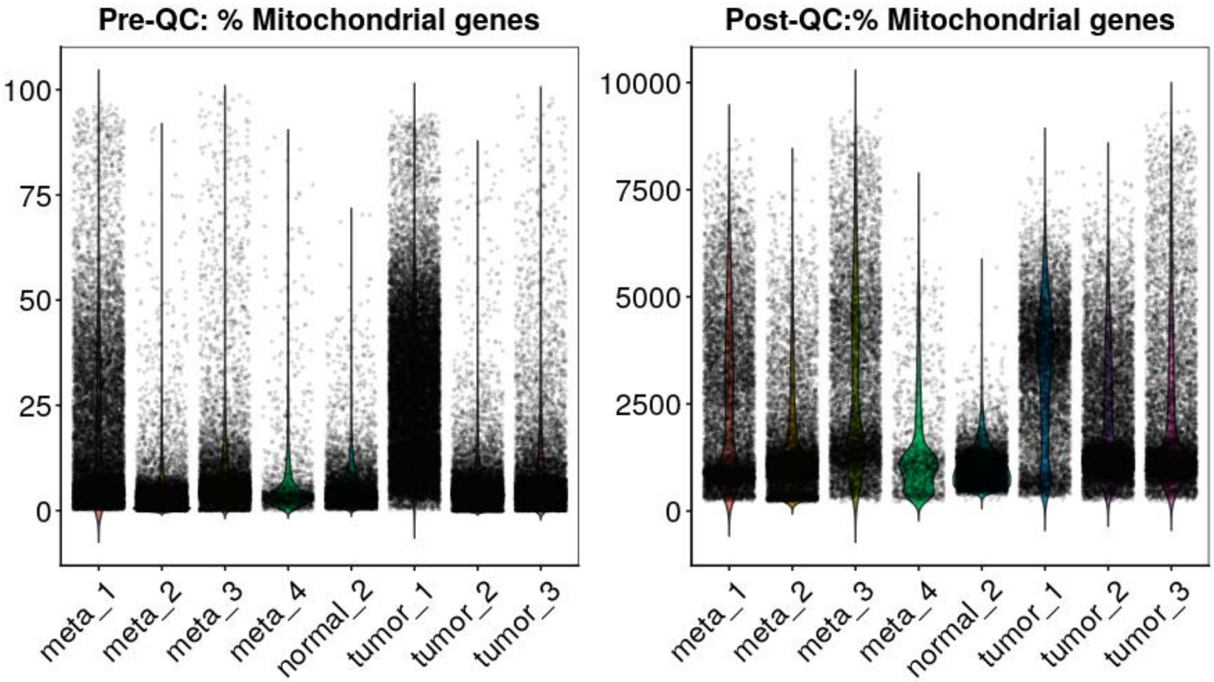


Supplementary Figure S8. GSE197177: percentage of mitochondrial reads per cell before quality-control filtering (left). Unfiltered cells span the full 0–100% range, and the filtering step removed this tail. The right-hand panel is titled as the post-filter mitochondrial percentage but was generated from nFeature_RNA rather than percent.mt, and therefore shows the post-filter distribution of detected genes per cell rather than of mitochondrial content; it duplicates Supplementary Figure S6 (right). [AUTHORS: replace this panel with percent.mt before posting, then delete this sentence.]

### Supplementary Figure S9

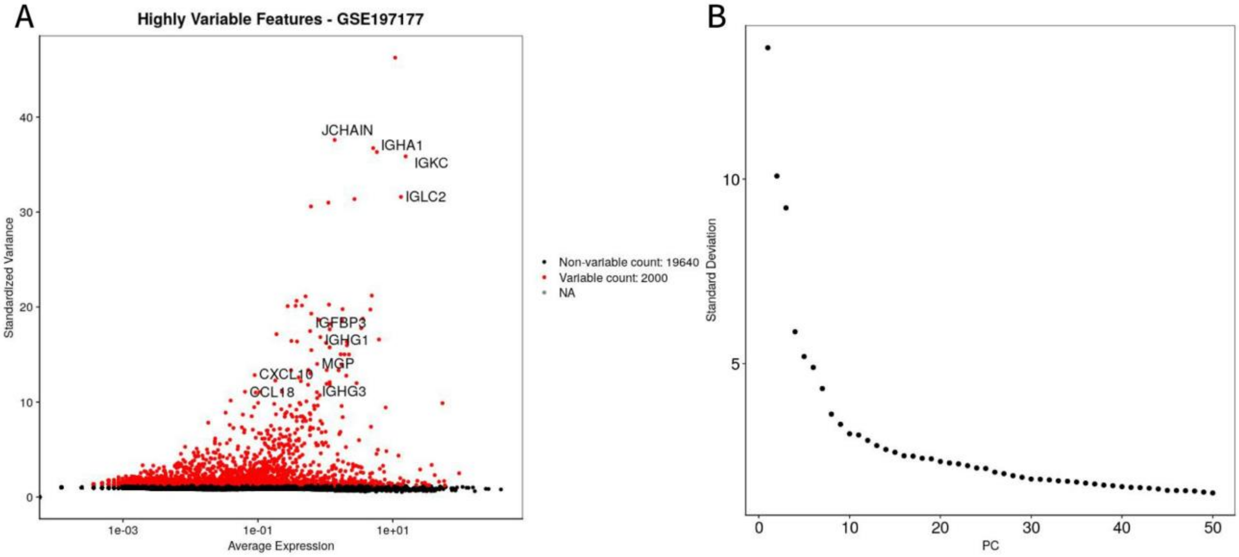


Supplementary Figure S9. GSE197177: feature selection and dimensionality. (A) Mean–variance relationship for all genes, with the 2,000 selected highly variable features in red against 19,640 non-variable genes. The top-ranked features are dominated by immunoglobulin genes (JCHAIN, IGHA1, IGKC, IGLC2, IGHG1, IGHG3) together with chemokine and stromal genes (CXCL10, CCL18, MGP, IGFBP3), consistent with the plasma-cell and myeloid content of this cohort. (B) Standard deviation of the first 50 principal components, used to select the components carried into clustering.

### Supplementary Figure S10

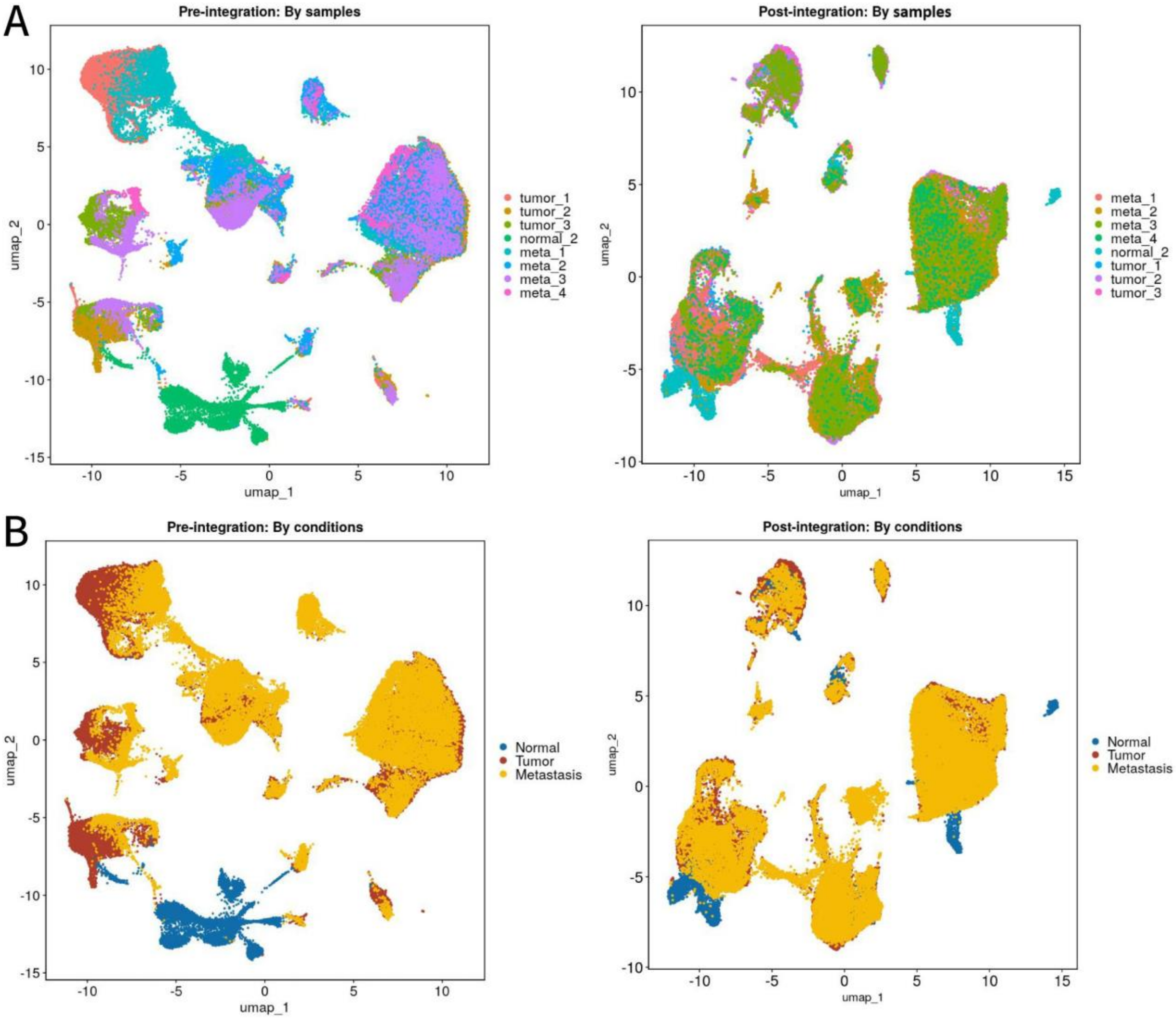



Supplementary Figure S10. GSE197177: effect of integration. UMAP embeddings before (left) and after (right) integration, coloured by specimen (A) and by condition (B). Before integration several clusters are occupied by a single specimen; after integration clusters draw cells from multiple specimens while the separation between adjacent normal, primary tumour and hepatic metastasis is preserved where it reflects biology. The cell-type annotation used for the VEGFA and receptor analyses in this cohort was made on the integrated embedding.

### Supplementary Tables

Supplementary Tables S1 to S17 are supplied as the accompanying workbook VEGF_Supplementary_Tables.xlsx, with one worksheet per table and a contents sheet. Cell numbers quoted below are taken from the analysis output reproduced in those sheets. Supplementary Table S18 is given in full at the end of this document.

**Supplementary Table S1.** Quality control, feature selection and clustering parameters for each cohort: specimens analysed, cells retained after filtering, highly variable features selected, genes tested, principal components inspected, clustering resolution, clusters obtained and cell types annotated, with a cross-reference to the corresponding quality-control figures. Filtering thresholds are those applied in the processing script.

**Supplementary Table S1b.** Cells assigned to each annotated cell type in each cohort, derived from the composition tables.

**Supplementary Table S2.** Genes defining each annotated cell population in GSE278688. Each cell type was compared against all remaining cells by Wilcoxon rank-sum test; the table reports the average log2 fold change, the fraction of cells expressing the gene within the cell type and among all other cells, and the unadjusted and Bonferroni-adjusted P values. 3,044 genes are listed across 8 populations.

**Supplementary Table S3.** Genes defining each annotated cell population in GSE197177, computed as for Supplementary Table S2. 3,645 genes are listed across 8 populations.

**Supplementary Table S4.** Cells of each annotated type in each of the 18 GSE278688 specimens, with the percentage of that specimen’s cells accounted for by each type.

**Supplementary Table S5.** Cells of each annotated type in each of the 8 GSE197177 specimens, with the percentage of that specimen’s cells accounted for by each type.

**Supplementary Table S6.** Cells of each annotated type in adjacent normal and in tumour in GSE278688. Percentages are of all cells in the cohort, so that the adjacent normal and tumour rows together sum to 100%.

**Supplementary Table S7.** Cells of each annotated type per patient and condition in GSE197177, with the counts of cells of all other types from which the binomial model was fitted. Primary tumour and hepatic metastasis are combined in the Tumor group; see Supplementary Note 1.

**Supplementary Table S8.** Generalised linear mixed model of cell-type composition in GSE278688, tumour against adjacent normal, with patient as a random effect. Odds ratios with 95% confidence intervals, P values and the direction and magnitude of the difference are given for each cell type.

**Supplementary Table S9.** Generalised linear mixed model of cell-type composition in GSE197177, specified as for Supplementary Table S8. The limitation described in Supplementary Note 1 applies to every row of this table.

**Supplementary Table S10.** Pairwise comparisons of angiogenesis, VEGF signalling, extracellular matrix and epithelial-to-mesenchymal transition module scores between cell types in GSE278688 (Wilcoxon rank-sum, Holm-adjusted). 28 comparisons for each of the four modules.

**Supplementary Table S11.** The same four module-score comparisons in GSE197177.

**Supplementary Table S12.** Pairwise comparisons of VEGFA expression between cell types in GSE278688 (Wilcoxon rank-sum, Holm-adjusted), 28 comparisons.

**Supplementary Table S13.** Pairwise comparisons of VEGFA expression between cell types in GSE197177, 28 comparisons.

**Supplementary Table S14.** VEGFA expression in tumour against adjacent normal with all cells pooled, in both cohorts.

**Supplementary Table S15.** Gene set enrichment analysis against Gene Ontology for each cell type in GSE278688: normalised enrichment score, P value, adjusted P value and q value, with the leading-edge genes given both as Entrez identifiers and as symbols, and a column listing any VEGF ligand or receptor gene present in each leading edge. 229 terms reached significance. A final column marks the 39 rows displayed in figure 3. Terms were selected for display by restricting gene set size to 15–300 genes, removing root-level ontology terms and terms describing organ systems absent from pancreatic tissue, collapsing terms that shared at least half of their leading-edge genes with a more significant term, and retaining the six most significant remaining terms per cell type; each selected term is then marked in every cell type in which it is significant.

**Supplementary Table S16.** Gene set enrichment analysis against Gene Ontology for each cell type in GSE197177, reported as for Supplementary Table S15. 445 terms reached significance. A final column marks the 43 rows displayed in figure 3, selected as for Supplementary Table S15.

**Supplementary Table S17.** Membership and source of the gene sets scored in this study, with MSigDB identifiers.

### Supplementary Note 1. Structure of the condition comparison in GSE197177

In GSE197177 the adjacent normal group consists of a single specimen from a single patient, while all four patients contribute tumour tissue. The mixed model in Supplementary Table S9 includes a patient random effect, but that term cannot absorb between-patient variation in a group with one patient, and so each comparison of tumour against adjacent normal in this cohort rests on one normal specimen. The consequence is visible in the epithelial result: epithelial cells are estimated at 40.75-fold higher in normal than in tumour here, whereas in GSE278688, where five adjacent normal specimens are available, epithelial cells are 25.84-fold higher in tumour. The single normal specimen in GSE197177 is 60.7% epithelial, which is sufficient to produce the reversal on its own.

In addition, the condition variable in this cohort has two levels rather than three: the four hepatic metastasis specimens are combined with the three primary tumour specimens in the Tumor group. Comparisons of cell type and of VEGFA expression between cell types, which do not use the condition variable, are unaffected by either point. Condition-level statements in this cohort are reported for completeness and the cohort is not used to support any claim about change with disease; those claims rest on GSE278688 and on the tissue proteome.

### Supplementary Table S18

#### Association of cyst fluid VEGF-A with patient and lesion characteristics

Cyst fluid VEGF-A was tested against every patient and lesion characteristic recorded for the 163 resected specimens, to establish whether the concentration, and therefore the diagnostic threshold applied to it, depends on who the patient is rather than on what the lesion is. Associations are reported overall and separately within serous cystic neoplasm (SCN) and within intraductal papillary mucinous neoplasm (IPMN) of all grades, because an association present only in the pooled cohort reflects the composition of that cohort rather than a property of the analyte.

#### a, Continuous variables (Spearman rank correlation with VEGF-A)

| Variable | All specimens | Within SCN | Within IPMN |
| --- | --- | --- | --- |
| Age (years) | +0.07 (n=163); P = 0.359 | +0.12 (n=27); P = 0.562 | −0.03 (n=73); P = 0.800 |
| Cyst size (cm) | −0.05 (n=163); P = 0.509 | −0.04 (n=27); P = 0.830 | −0.01 (n=73); P = 0.928 |
| Fluid glucose (mg/dL) | +0.40 (n=138); P < 0.001 | +0.22 (n=23); P = 0.319 | +0.13 (n=61); P = 0.310 |
| Fluid CEA (ng/mL) | −0.25 (n=144); P = 0.002 | −0.08 (n=21); P = 0.717 | +0.39 (n=67); P = 0.001 |
| Serum CA19-9 (U/mL) | −0.24 (n=94); P = 0.018 | −0.42 (n=17); P = 0.095 | −0.20 (n=46); P = 0.193 |
| Fluid amylase (U/L) | −0.25 (n=83); P = 0.025 | +0.06 (n=14); P = 0.829 | −0.08 (n=32); P = 0.657 |

Correlation coefficient with the number of specimens contributing to each test in parentheses. All tests are two-sided and no adjustment was made for multiplicity.

#### b, Categorical variables (median VEGF-A, pg/mL)

| Variable | n | Median VEGF-A by category | P |
| --- | --- | --- | --- |
| Sex (female / male) | 163 | 2,706 / 3,016 | 0.602 |
| Duct involvement (branch / main / mixed) | 65 | 1,640 / 2,589 / 2,859 | 0.085 |
| Self-reported race (Black / White) | 162 | 9,166 / 2,767 | 0.379 |
| Discovery (incidental / symptomatic) | 163 | 4,369 / 2,272 | 0.002 |

Continuous variables were tested by Spearman rank correlation and categorical variables by Wilcoxon rank-sum or Kruskal-Wallis test as appropriate. Neither age, sex, cyst size, duct involvement nor self-reported race was associated with cyst fluid VEGF-A. The associations with glucose, CEA, CA19-9 and amylase in the pooled cohort are between-diagnosis effects: each disappears within SCN and within IPMN, with the single exception of CEA within IPMN.

### Supplementary Note 2. Expanded methods

This note gives the full methods summarised in the main text.

##### Single-cell data and processing

Publicly available single-cell RNA-sequencing datasets of treatment-naive human pancreatic tissue were obtained from the Gene Expression Omnibus. GSE278688[34] is a study of neural invasion in pancreatic ductal adenocarcinoma combining single-cell, single-nucleus and spatial transcriptomics; we used only the single-cell tissue samples deposited under that accession and none of the spatial data, and no analysis presented here addresses neural invasion. After exclusion of peripheral blood these comprised 18 tissue samples (5 adjacent normal, 13 primary tumors; 103,934 cells after quality control), with patient ages 40 to 81 years, both sexes represented and tumors spanning stages IA to III. GSE197177 comprised 8 tissue samples from 4 patients (1 adjacent normal, 3 primary tumor, 4 hepatic metastasis; 60,559 cells). Peripheral blood samples were excluded throughout to restrict analysis to the tissue-resident microenvironment.

Analyses used Seurat v5.3.1[82] in R v4.3.2. Datasets were filtered on detected genes, total unique molecular identifier counts and mitochondrial transcript fraction; thresholds are given in Supplementary Table S1, and per-specimen quality-control, feature-selection and integration diagnostics in Supplementary Figures S1-S10. Data were normalized with Normalize Data, variable genes scaled, and principal components retained for dimensionality reduction. Shared nearest-neighbor graphs were clustered at resolution 0.3 in GSE278688 (17 clusters) and 0.5 in GSE197177 (24 clusters). Cluster markers were identified with FindAllMarkers using the Wilcoxon rank-sum test; the complete marker lists are given in Supplementary Tables S2 and S3. Annotation used canonical lineage markers: EPCAM, KRT8, KRT18 and KRT19 (epithelial); COL1A1, COL1A2, COL6A3, DCN and LUM (fibroblast); PECAM1, CLDN5, CLEC14A, VWF and RAMP3 (endothelial); CD68, C1QA, C1QC, MARCO and FABP4 (macrophage); S100A8, S100A9, CD14, FCN1 and LYZ (monocyte); CD3D, CD8A and GZMA (T cell); NKG7, GNLY and GZMA (NK); CD79A, JCHAIN, MS4A1, IGHG1 and IGHG3 (B cell); TPSB2, TPSAB1, MS4A2, GATA2 and KIT (mast).

#### Compositional, enrichment and signature analysis

Cell-type composition was computed per specimen and is tabulated in Supplementary Tables S4 to S7. Differential abundance between tumor and adjacent normal tissue was quantified by generalized linear mixed model, fitting for each cell type the count of cells of that type against the count of all other cells in the specimen as a binomial response, with patient as a random intercept; odds ratios are reported with 95% confidence intervals (Supplementary Tables S8 and S9). The structural limitation of this comparison in GSE197177 is set out in Supplementary Note 1. For each annotated cell type, genes were ranked by average log2 fold change relative to all other cells and tested for Gene Ontology biological process enrichment by gene set enrichment analysis[83] (gseGO, clusterProfiler[84]), with Benjamini-Hochberg-adjusted $P < 0.05$ considered significant. Leading-edge membership was resolved from Entrez gene identifiers and tabulated per compartment for the VEGF ligand family (VEGFA, VEGFB, VEGFC, PGF) and receptors (KDR, FLT1, FLT4, NRP1, NRP2). Per-cell signature scores were computed with UCell[85], and compared between cell types by Wilcoxon rank-sum test with Holm adjustment (Supplementary Tables S10 and S11); VEGFA expression was compared between cell types and between conditions by the same test (Supplementary Tables S12 to S14), for BIOCARTA_VEGF_PATHWAY, HALLMARK_EPITHELIAL_MESENCHYMAL_TRANSITION and the angiogenesis and extracellular matrix organisation sets listed in Supplementary Table S17.

#### Tissue proteomics

Quantitative proteomic profiles were obtained for 370 pancreatic tissue specimens: non-diseased pancreas (n = 45), normal-adjacent tissue (n = 102), low-grade IPMN (n = 30), high-grade IPMN (n = 26), invasive IPMN (n = 8), PDAC (n = 145) and other lesions (n = 14), yielding 10,246 quantified protein groups. Data were acquired by data-independent acquisition[86] and processed in Spectronaut. Proteins were identified by UniProt accession: VEGF-A P15692, KDR P35968, FLT1 P17948, NRP1 O14786, NRP2 O60462, thrombospondin-1 P07996 and annexin A2 P07355. The search space contained only the canonical VEGF-A sequence, with no isoform-distinguishing entries, so no isoform-level inference is possible from these data. Recovery is reported throughout as the proportion of specimens in which a protein was quantified, which is a property of the measurement rather than of surface availability.

Because untargeted mass spectrometry produces values missing not at random for low-abundance secreted proteins[87], two readouts were analyzed separately: the proportion of specimens in which a protein was detected, and its quantity among detected specimens. Detection and abundance were therefore analyzed as separate outcomes; the statistical treatment of each is given under Statistical analysis below. Proteome depth is defined throughout as the number of protein groups quantified in a specimen, and acquisition plate and run order were parsed from the raw file identifiers. Because histologic group proved confounded with acquisition order, the analyses of disease-associated change are restricted to the 109 specimens acquired on a single plate within a single run window, comprising non-diseased pancreas, low-grade IPMN, high-grade IPMN and invasive IPMN; the normal-adjacent and PDAC groups fall outside that window and are not used in those comparisons. Compartment content was estimated from marker-protein z-score means (myeloid and mast: CD68, CD163, AIF1, LYZ, S100A9, CSF1R, MRC1, ITGAM, PTPRC, TPSAB1; epithelial: KRT19, KRT8, EPCAM; endothelial: PECAM1, VWF, CDH5); these scores impute zero for undetected markers and are used descriptively only.

#### VEGF-A immunoassay

VEGF-A was measured by quantitative sandwich enzyme-linked immunosorbent assay (Quantikine, R&D Systems, Minneapolis, MN) following the manufacturer's protocol. Cyst and duct fluid was assayed at 1:20 dilution (10 microlitres of specimen with 90 microlitres of calibrator diluent RD6U and 100 microlitres of assay diluent RD1W); specimens reading above the standard range were re-assayed at 1 microlitre. Serum was assayed undiluted. Pancreatic fluid amylase, measured in the clinical laboratory as part of routine cyst fluid analysis, was available for 83 of the 163 specimens and is used only to index communication between the cyst and the pancreatic ductal system. Specimens were run as single determinations; Concentrations are reported in pg/mL corrected for dilution.

The resected cohort comprised 163 pancreatic cyst and duct fluid specimens with surgical pathology as given in Table 3a; invasive IPMN was treated as the malignant form throughout. This is the same specimen series reported in J Am Coll Surg 2021; 233:426-434[15], with identical diagnostic group counts. The analyses of these specimens presented here are therefore a reanalysis of a published series rather than an independent replication and are reported as such. An independent EUS-FNA surveillance cohort of 31 patients with suspected SCN was analyzed separately. Freeze-thaw stability was assessed in 8 specimens by re-assay after an additional cycle. For the surveillance cohort, the presence or absence of a VHL mutation or loss of heterozygosity had been recorded in the clinical dataset for 28 of the 31 patients; that testing was part of routine molecular cyst fluid analysis rather than performed for this study, and the values are used descriptively only.

#### Statistical analysis

All tests were two-sided, and no adjustment was made for multiplicity across the diagnostic analyses, which are reported as prespecified evaluations at previously published thresholds rather than as a search over cut-offs; readers should interpret the accompanying intervals accordingly. Analyses were performed in Python 3 using NumPy, SciPy, pandas and statsmodels, and in R for the single-cell workflow as described above. The bootstrap used a fixed random seed.

**Single-cell data.** Differential abundance of cell types between tumor and adjacent normal tissue was tested by generalised linear mixed model, fitting for each cell type the count of cells of that type against the count of all other cells in the specimen as a binomial response with patient as a random intercept, and reported as odds ratios with 95% confidence intervals. VEGFA expression was compared between cell types and between conditions by two-sided Wilcoxon rank-sum test with Benjamini-Hochberg adjustment. Per-cell UCell signature scores were compared across cell types by Kruskal-Wallis test with pairwise comparison between adjacent ranked groups. Gene set enrichment used gseGO in clusterProfiler on genes ranked by average log2 fold change relative to all other cells, with Benjamini-Hochberg-adjusted $P < 0.05$ as the significance threshold; results are reported as normalised enrichment score, adjusted P value and leading-edge membership, the last resolved from Entrez gene identifiers. Counts of leading edges are counts of distinct enriched terms containing at least one gene of interest.

**Clustering of cells within donors.** Per-cell tests treat individual cells as independent observations and therefore do not account for the clustering of cells within donors. With 103,934 and 60,559 cells, very small P values follow from sample size rather than from effect magnitude, and we report them descriptively alongside the effect sizes and group medians shown in the figures. Donor-level pseudobulk aggregation was not performed in this analysis. Conclusions about compartmental ranking rest on reproducibility of the ordering across two independent cohorts rather than on these P values.

**Tissue proteomics.** Because untargeted mass spectrometry yields values that are missing not at random for low-abundance secreted proteins, detection and abundance were analyzed as separate outcomes and no missing values were imputed. Detection proportions were compared across the ordered disease spectrum by the Cochran-Armitage test for linear trend with equally spaced scores. Quantity among specimens in which a protein was detected was compared by Kruskal-Wallis test, which is an omnibus test of group difference and is not evidence of an ordered trend or of any specific pairwise contrast. Detection was modelled by logistic regression on ordered group rank with proteome depth, defined as the number of protein groups quantified per specimen, as a covariate; acquisition plate and run order, parsed from raw file identifiers, were examined as further covariates. We did not attempt to recover the excluded contrasts by modelling batch as a random effect or by applying a ComBat-style adjustment. Both require batch and biological group to be at least partially crossed, and here they are nested: every non-diseased and every IPMN specimen sits in one plate and run window and all but one PDAC specimen sits outside it, so a batch term and a group term are not separately identifiable, and any adjustment would remove the group effect along with the batch effect. Restriction to the window in which the groups are comparable is the only treatment these data support. The restriction of these comparisons to a single acquisition plate and run window is described under Tissue proteomics above. Compartment content was estimated as the mean of per-protein z-scores of log2 quantity for the marker sets listed above; undetected markers were assigned a z-score of zero, which biases these scores toward specimens of greater proteome depth, and they are therefore used descriptively and not as adjusted covariates in any reported inference. Label-free intensities were not compared between different proteins at any point, since peptide ionization efficiency differs between proteins and such ratios are not interpretable.

**Between-specimen dispersion.** Dispersion was quantified as the standard deviation of log2 quantity across specimens, computed among detected specimens only and restricted to proteins recovered from at least 20 of the specimens in the single acquisition window, giving 9,677 proteins of the 10,246 quantified. The specimen set for this analysis is the full set of 156 specimens falling within that plate and run window, which is wider than the 109-specimen four-group set used for the comparisons between histologic groups: dispersion is a property of the measurement across patients and does not involve a contrast between groups, so no restriction to comparable groups is required. VEGF-A was recovered from 42 of those 156 specimens. Sensitivity of the reported percentile to the minimum-detection requirement, to left-censoring and to the choice of estimator is reported in Results. Because dispersion depends on abundance in label-free proteomics, an expected dispersion was obtained for each protein as the median dispersion of all proteins falling in the same abundance bin, using 20 equal-count bins of median log2 quantity; the reported percentile is the proportion of all included proteins with a smaller residual from that expectation. Association between a protein and a compartment score was quantified by Spearman rank correlation among specimens in which the protein was detected, so that the number of observations differs between proteins and is stated in each case.

**Immunoassay and diagnostic performance.** Concentrations were compared across diagnoses by Kruskal-Wallis test and between pairs of groups by Mann-Whitney test, on untransformed values. Diagnostic performance is reported primarily as sensitivity and specificity at the two previously published thresholds of 5,000 and 8,500 pg/mL, with 95% Wilson score confidence intervals. Positive and negative likelihood ratios are reported with 95% confidence intervals computed on the logarithmic scale by the method of Simel; a likelihood ratio is not estimable when the corresponding proportion is 0 or 1, and this is stated where it occurs rather than being replaced by a continuity-corrected value. Areas under the receiver operating characteristic curve were computed from the Mann-Whitney U statistic and are reported with percentile confidence intervals from 4,000 stratified bootstrap resamples. Predictive values are not reported, because they depend on the composition of a surgical cohort enriched for lesions selected for operation; likelihood ratios are given instead. Paired fluid and serum concentrations were compared by Spearman rank correlation.

**What was not done.** No multiplicity adjustment was applied across the diagnostic comparisons; no missing proteomic values were imputed; donor-level pseudobulk estimates were not computed; no cut-off was selected from these data; all thresholds being taken from prior publications; and no interaction or subgroup analysis beyond those reported was performed. Analyses were not preregistered.

Two further limitations bear on the measurements reported here. Systemic VEGF-A was measured in serum, which is subject to release from platelets during clotting and therefore overstates the circulating pool relative to platelet-poor plasma; the serum comparison here is used only to establish that fluid and blood are uncoupled, and it should not be read as a measurement of systemic availability. And the single-cell conclusion that no VEGF receptor marks the epithelial compartment rests on marker-ranked enrichment, which is subject to dropout: low-level receptor transcription in a minority of epithelial cells would not be detected by this approach, and the claim is therefore one about compartmental enrichment rather than about absolute absence.

### Supplementary Note 3. Supporting analyses

#### Recovery of the VEGF receptors relative to other receptor tyrosine kinases

The VEGF receptors were present in the same proteomes but differed sharply in detectability. KDR, the principal signalling receptor for angiogenesis, was recovered from 4 of 370 specimens (1.1%), and in those 4 the endothelial marker score was elevated ($P = 0.002$); this is a mass-spectrometry recovery result and does not measure receptor abundance or surface availability. FLT1 was detected in 346 specimens (93.5%), NRP1 in 369 (99.7%) and NRP2 in 275 (74.3%). Receptor-family detectability in bulk tissue is therefore not restricted to the endothelial compartment; only KDR behaves as a rare, endothelium-associated protein. This is consistent with the appearance of NRP1 in macrophage leading edges above and with the established expression of neuropilins on non-endothelial cells[26], and it narrows the compartmental claim to KDR specifically. Because bottom-up proteomics under-represents transmembrane proteins, we asked whether the non-recovery of KDR could be a property of that protein class rather than of KDR itself. It is not. Fourteen other single-pass receptor tyrosine kinases were quantified in the same 370 specimens at a median recovery of 89.9%, including EGFR in 370 (100%), PDGFRB in 369 (99.7%), IGF1R in 368 (99.5%), INSR in 367 (99.2%), DDR1 in 352 (95.1%), FGFR1 in 349 (94.3%), EPHB4 in 337 (91.1%), ERBB2 in 328 (88.6%), EPHA2 in 314 (84.9%), MET in 305 (82.4%), PDGFRA in 301 (81.4%), AXL in 248 (67.0%), ERBB3 in 197 (53.2%) and KIT in 119 (32.2%), alongside FLT1 from the same receptor family. Nor can the rarity of endothelium account for it: the vessel-restricted proteins PECAM1 and VWF were recovered from all 370 specimens, endoglin from 369 (99.7%) and CDH5 from 353 (95.4%). KDR at 1.1% is therefore the exception within its own protein class and among proteins confined to the same compartment, not an instance of a general bias against membrane receptors. This does not make recovery a measure of surface abundance, but it removes the most obvious technical explanation for the difference between KDR and the other VEGF receptors. Independent antibody-based evidence is concordant with the compartmental assignment: in the Human Protein Atlas[42], immunohistochemical profiling across normal human tissues localizes KDR to endothelial cells, and its single-cell classification is group-enriched to endothelial cells and fibroblasts and records no detection in immune cells. That resource is not specific to pancreatic neoplasia and does not substitute for staining of these specimens, which we did not perform; it does mean that the localization inferred here from ranked marker lists agrees with protein-level localization established by a different method in a different cohort.

The wider angiogenic axis was largely below the dynamic range of the measurement: PGF, VEGFD, ANGPT1, TIE1, TEK and PDGFB were not identified in any specimen, while ANGPTL2 and FGF2 were near-universal. That an untargeted 10,246-protein experiment recovers neither the angiopoietin ligands nor their receptor cautions against reading non-detection of this protein class as evidence of absence.

#### Fibroblast leading-edge membership

Fibroblasts were also enriched for angiogenesis and blood vessel development, but with a leading edge containing no VEGF ligand or receptor gene in either cohort. In GSE278688 it comprised DCN, SERPINF1, SPARC, ADAMTS1, THBS1, COL4A1, COL4A2 and COL18A1; in GSE197177 the same set recurred with THBS2 in place of THBS1. This set is dominated by endogenous angiogenesis inhibitors, decorin[36], pigment epithelium-derived factor[37] and thrombospondin[38], and by the parent collagens of matrix-derived antiangiogenic fragments, arresten[39] and canstatin[40] from COL4A1 and COL4A2 and endostatin[41] from COL18A1. Fibroblasts therefore annotate to angiogenesis terms because they generate matrix machinery that restrains vessel formation, not because they co-produce the ligand; reproduction across two independent cohorts argues against a chance annotation artefact.

#### Detection limit and the interpretation of KDR non-recovery

Non-recovery of a protein from an untargeted acquisition can reflect either genuine absence or an abundance below the practical detection limit. Four analyses of the 370-specimen tissue proteome distinguish these for KDR.

First, position in the dynamic range. The practical detection floor, taken as the first percentile of quantified log2 intensities within each specimen, had a median of 3.55 (interquartile range 3.15 to 4.12). KDR was quantified in 4 specimens at log2 intensities of 5.44, 5.51, 9.11 and 10.52, so its weakest quantification lies 1.89 log2 units, or 3.7-fold, above that floor and its strongest lies roughly 130-fold above it. Its median intensity among specimens where it was quantified, 7.31, exceeds the proteome median of 7.05 and exceeds FLT1 (6.37), NRP1 (6.46), NRP2 (5.69), CDH5 (6.56) and EGFR (6.41).

Second, comparison with proteins of equivalent abundance. Detection frequency across the proteome is a steep function of abundance, rising from 50.6% for proteins with median quantified intensity between log2 4.5 and 5.0 to 99.2% above log2 7.0. Of the 975 proteins quantified at an intensity within 0.25 log2 units of KDR, the median recovery was 99.2% and KDR was the only protein recovered from 4 or fewer specimens. Conversely, the 54 proteins recovered from 1 to 6 specimens had a median quantified intensity of 4.87, placing KDR at the 92.6th percentile of that group.

Third, proteome depth. Depth did not differ between KDR-positive and KDR-negative specimens (Mann-Whitney $P = 0.46$); two of the four KDR-positive specimens fell in the lowest 13% of depth, and 335 of the 366 KDR-negative specimens were deeper than the shallowest KDR-positive specimen.

Fourth, endothelial content. Scoring each specimen on PECAM1, VWF, endoglin and CDH5, the four KDR-positive specimens ranked at the 84.6th, 91.4th, 92.2nd and 93.5th percentiles (Mann-Whitney $P = 0.0016$), consistent with an endothelial assignment. Endothelial content nonetheless does not determine recovery: 53 of the 366 KDR-negative specimens had an endothelial score above that of the weakest KDR-positive specimen. NRP1, by contrast, tracks endothelial content continuously (Spearman rho = 0.81) and is recovered from 99.7% of specimens.

Taken together these bound the interpretation. Where KDR is not recovered its abundance lies below a floor of approximately log2 3.5, at least fourfold below its level in the weakest positive specimen. Simple dilution of a uniformly present endothelial protein would predict a graded relationship with endothelial content and recovery comparable to other proteins of similar abundance; neither is observed. The pattern is instead discontinuous, with KDR absent from almost all specimens and abundant in a few. One caveat is not addressed by these data: the four quantifications are reported at protein-group level without peptide-level confirmation, and targeted acquisition by parallel or selected reaction monitoring with a stable-isotope-labelled standard would both confirm them and establish an absolute limit of detection.

#### Per-receptor leading-edge counts

Counts of significantly enriched Gene Ontology biological process terms whose leading edge contained each VEGF receptor, resolved from the gene set enrichment output. GSE278688 endothelial cells: KDR 46, NRP1 46, FLT1 41, NRP2 36 (48 distinct terms contained at least one receptor). GSE197177 endothelial cells: KDR 72, NRP1 68, FLT1 57 (72 distinct terms). GSE197177 macrophages: NRP1 40. GSE197177 fibroblasts: NRP2 7. No VEGF receptor entered a leading edge in the epithelial compartment of either cohort. Mast cells returned no significantly enriched terms in GSE278688, so statements about the compartmental distribution of VEGFA leading-edge membership apply to the compartments for which enrichment results were returned.

#### Small-sample sensitivity of the VEGF-A detection trend

The ordered-stage logistic regression of VEGF-A detection within the single acquisition window (plate S1, contiguous injections 504 to 719; $n = 109$, 32 detections) was repeated with Firth penalised likelihood, which corrects the small-sample bias arising from 8 invasive IPMN specimens. The penalised estimate was an odds ratio of 1.38 per stage (95% CI 0.85 to 2.22, $P = 0.192$) with proteome depth as a covariate, against 1.39 (0.86 to 2.25, $P = 0.183$) from the unpenalised model. Entering stage categorically rather than as an ordered score gave odds ratios relative to non-diseased pancreas of 1.59 (0.49 to 5.15) for low-grade IPMN, 1.31 (0.40 to 4.24) for high-grade IPMN and 5.02 (0.71 to 35.51) for invasive IPMN, with no ordered pattern and all intervals including unity. The null inference is therefore not an artefact of the equal-spacing assumption or of the small invasive group.

#### Dispersion under alternative estimators and strata

Abundance-adjusted between-specimen dispersion percentiles, computed among detected specimens within the single acquisition window. SD denotes the standard deviation of log2 quantity; MAD denotes the median absolute deviation scaled to the normal distribution. Pooled analyses use all groups in the window (9,677 proteins); within-IPMN analyses use low-grade, high-grade and invasive IPMN specimens only (9,181 proteins).

VEGF-A: 98.3rd percentile (SD, pooled), 72.2nd (SD, within IPMN), 74.3rd (MAD, pooled), 58.5th (MAD, within IPMN).

Annexin A2: 3.8th (SD, pooled), 7.9th (SD, within IPMN), 16.1st (MAD, pooled), 15.6th (MAD, within IPMN).

THBS1: 97.3rd (SD, pooled), 99.2nd (SD, within IPMN), 96.9th (MAD, pooled), 98.6th (MAD, within IPMN).

The ranking of VEGF-A relative to annexin A2 is preserved under every estimator and stratum, but its absolute position is not: pooled dispersion conflates differences in case mix with within-disease variability, and under a robust estimator restricted to IPMN specimens VEGF-A lies near the middle of the measured proteome. The main text states the requirement as unmet for a pooled surgical population rather than as a uniform property of the analyte.

#### Sensitivity of the between-patient dispersion result

Tumor-associated remodeling is bidirectional: fibroblast, endothelial, mast and myeloid populations are enriched in tumor while T and B cells are depleted (Fig. 2b; Supplementary Table S8). A ligand transcribed across several compartments that move in opposite directions should vary more between specimens than a protein drawn from one compartment or from none. Among specimens acquired in a single batch, VEGF-A had a between-specimen standard deviation of 1.86 on a log2 scale against 0.90 for the median protein at the same abundance, placing it at the 98.3rd percentile of abundance-adjusted dispersion across all 9,677 proteins quantified in at least 20 specimens, more variable between patients than 98% of the measured proteome (Fig. 7a, b). Thrombospondin-1 ranked at the 97.3rd percentile and the fibrillar collagens COL1A2, COL1A1 and COL3A1 at the 95.7th, 94.4th and 94.2nd. Annexin A2 lay at the opposite extreme, at the 7.7th percentile. Because a dispersion computed only among specimens in which the protein was detected is conditional on detection, and VEGF-A was recovered from a minority of specimens, we tested the result against that assumption three ways. Raising the minimum-detection requirement from 20 to 40 specimens left the ranking unchanged (VEGF-A 98.4th, annexin A2 6.2nd). Treating non-detection as left-censoring and imputing each undetected value at the first percentile of that specimen, so that all 156 specimens contribute, placed VEGF-A at the 91.1st percentile and annexin A2 at the 9.8th. Substituting an interquartile estimator for the standard deviation placed VEGF-A at the 67.6th percentile and annexin A2 at the 27.4th, which indicates that the excess variance of VEGF-A is concentrated in the tails of its distribution rather than spread evenly across it. The ordering is preserved under every estimator, and the tails are the relevant property for the question asked here, since an individual patient lies somewhere in that distribution; but the 98.3rd percentile figure is specific to a standard-deviation estimator computed among detected specimens, and we state it as such.

The source of that variability differs (Fig. 7c). COL1A1 was closely tracked by a fibroblast marker score (Spearman rho = 0.89) and THBS1 moderately so (rho = 0.66), so their variation is largely attributable to fibroblast content. VEGF-A was only weakly associated with a myeloid and mast score (rho = 0.39, n = 42 detected specimens) and similarly weakly with an epithelial score (rho = 0.30), so no single compartment accounts for it, while annexin A2 was uncorrelated with epithelial content (rho = 0.04). VEGF-A is therefore the most variable of these proteins and the one whose variability is least explained by any one cellular source, which is what a ligand drawn from several compartments of oppositely changing abundance would be expected to look like.

#### Principal-component structure of the tissue proteome

The non-diseased and normal-adjacent specimens behave as one tissue in the proteome. Across the 5,842 proteins quantified in at least 90% of specimens, the two groups are not separable on either dominant axis of variation (PC1, 22.2% of variance, AUC 0.58, $P = 0.11$; PC2, 14.4%, AUC 0.55, $P = 0.34$), while normal-adjacent tissue separates from PDAC on PC1 with an AUC of 0.94. Acinar enzyme content is indistinguishable between them (AUC 0.51, $P = 0.88$) and 4 to 6 log2 units above PDAC, confirming that both retain pancreatic parenchyma and that the normal-adjacent specimens are not simply tumour-effaced tissue. The two groups do separate on PC4 (4.7% of variance, AUC 0.91), and that separation persists when the comparison is restricted to a shared acquisition window, so it is biological rather than technical; it is small relative to the disease axis and is consistent with a field effect in tissue adjacent to carcinoma. The separation seen on PC3 disappears under the same restriction (AUC 0.87 to 0.59) and reflects acquisition order. PC1 is strongly associated with proteome depth (Spearman rho = +0.83), which is the principal caveat on this decomposition and the reason the disease comparisons reported here are restricted to a single acquisition window.

The position in the single-cell cohorts is different and bears on every compositional statement made from them. No acinar or islet markers appear in either dataset, and the epithelial compartment is exclusively ductal by marker identity (KRT19, KRT7, MUC1, SOX9, EPCAM). The adjacent-normal samples of GSE278688 are 79% to 99% lymphocytes and contribute 238 epithelial cells in total across five specimens. Acinar cells are the most fragile population in the pancreas and are routinely lost during tissue dissociation, and the tissue proteome reported here shows the acinar compartment to be abundant in the same tissue type, so their absence from the sequencing data is a property of the preparation rather than of the tissue. The consequence for interpretation is that compositional comparisons in that cohort describe the populations recovered after dissociation rather than the cellular composition of pancreas, and the 25.8-fold epithelial difference between tumour and adjacent normal should be read in that light.

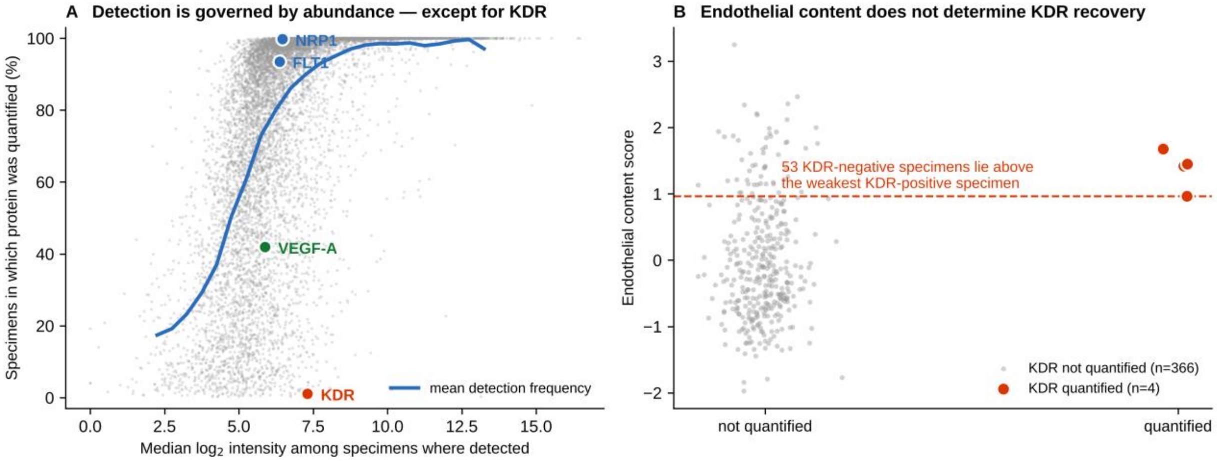


**Supplementary Figure S11.** KDR non-recovery is not explained by abundance, depth or endothelial content. (A) Each grey point is one of 10,246 protein groups, plotted as the percentage of 370 specimens in which it was quantified against its median log2 intensity among those specimens; the blue line is the mean detection frequency in 0.5 log2 bins. KDR lies far below the curve, while NRP1, FLT1 and VEGF-A lie on it. (B) Endothelial content score, computed from PECAM1, VWF, endoglin and CDH5, for specimens in which KDR was and was not quantified. The dashed line marks the weakest KDR-positive specimen; 53 KDR-negative specimens lie above it.

#### Supplementary Note 4. Extended discussion of the underlying biology

This note contains material removed from the main text to meet the journal word limit. Citations carry the numbering of the pre-revision manuscript until the EndNote bibliography in this document is updated.

VEGF-A occupies two apparently incompatible positions in pancreatic disease: widely reported as overexpressed in PDAC [[CITE: NEW RECORDS NEEDED]] and among the most consistently disappointing therapeutic targets, yet one of the most accurate single-analyte markers available for a pancreatic cystic lesion. In the quantitative tissue proteome reported here it is recovered from a minority of specimens and does not rise significantly across the progression sequence, a discrepancy we return to below. The clinical result reported here is that in resected lesions, cyst fluid VEGF-A distinguishes SCN from IPMN, with a positive likelihood ratio of 14.1 at 8,500 pg/mL in a differential that cross-sectional imaging and endoscopic ultrasound frequently cannot resolve, while having poor sensitivity for invasive IPMN at that same threshold.

The clinically important qualification is that the lesions above the threshold which are not SCN are not uniformly benign. Of the 5 IPMN exceeding 8,500 pg/mL, 2 were invasive, and 4 of 8 cystic neuroendocrine tumors also exceeded it. A high cyst fluid VEGF-A makes IPMN less likely as a class; it does not establish that an individual high-value lesion is benign, and it does not substitute for exclusion of a neuroendocrine lesion by other means. Together with the sensitivity of 2 of 11 for invasive IPMN, this defines a narrow indication: the assay contributes to distinguishing SCN from IPMN within a defined differential and contributes little to the detection of malignancy.

The single-cell and tissue proteomic analyses provide biological context rather than a mechanism established in these specimens. In the lineage containing IPMN and PDAC, VEGFA transcript is distributed rather than clonal, carried at highest per-cell level by mast[60,61] and myeloid cells[62–65] and at lower level by a large epithelial compartment. Its transcription is driven by hypoxia through hypoxia-inducible factor[66–68], and it is strongly zero-inflated, a minority of cells transcribing in every compartment, so disease-associated change appears as a change in the number of expressing cells; whether this corresponds to a larger total contribution to the secreted ligand pool is not established by these data. Receptor-associated transcriptional signatures are concentrated in the endothelium, and no VEGF receptor entered an epithelial marker signature in either cohort. The fibroblast angiogenesis signature contains no VEGF-axis gene and instead comprises genes with angiogenesis-regulatory roles, decorin[36], pigment epithelium-derived factor[37], thrombospondin[38], and the parent collagens of arresten[39], canstatin[40] and endostatin[41]; whether these exert net functional inhibition in this tissue was not tested.

A small fraction of T, B and natural killer cells carried VEGFA transcript in both cohorts, which raises the question of whether blocking the ligand would withdraw support from lymphoid populations. Two observations argue against it. No VEGF receptor entered a lymphoid marker signature in either cohort, the receptor set being confined to endothelium and, for NRP1, to macrophages, so low-level ligand transcript in a lymphocyte does not imply lymphoid dependence on the ligand; and T and B cells are the two populations depleted rather than enriched in tumor tissue here (Fig. 2b). The published direction of effect is the opposite in any case: VEGF-A impairs dendritic cell maturation and so suppresses T cell priming[47], upregulates inhibitory checkpoints on CD8 T cells[48], drives TOX-dependent CD8 exhaustion[49], and expands regulatory T cells and myeloid-derived suppressor cells, so that VEGF blockade restores dendritic cell maturation and T cell function and is synergistic with checkpoint inhibition[50,51]. This bears on the interpretation of the trial record: blockade would have been predicted to improve rather than impair anti-tumor immunity in these patients, which makes the absence of an overall survival benefit more informative about the pathway rather than less.

The immune compartment that VEGF blockade would be expected to engage in this tissue is therefore the myeloid one rather than the lymphoid one. NRP1 appeared in 40 macrophage leading edges in GSE197177 and was recovered from 99.7% of tissue specimens, whereas no lymphoid population carried a receptor in either cohort.

A consequence of this organization is measurable. Because tumor-associated compositional change runs in both directions, a ligand transcribed across several of those compartments varies between patients according to the mix each specimen contains. VEGF-A is accordingly the most variable of the proteins we examined once abundance is accounted for, at the 98.3rd percentile of the proteome, and the only one not attributable to a single compartment, whereas annexin A2, expressed independently of composition, sits at the 7.7th percentile. This supplies a measurement-level reason why VEGF-A behaves poorly as a tissue biomarker even where it is biologically active: the quantity recovered from a piece of tissue reports that specimen's cellular composition as much as its disease state. In tissue protein, VEGF-A was recovered from 41.9% of specimens, and the apparent increase in recovery across histologic groups did not survive adjustment for proteome depth. THBS1 was recovered from every specimen and differed between groups. We take from this that a secreted ligand transcribed sparsely across several compartments is poorly recoverable from whole-tissue lysate, which is a statement about compartment and dynamic range rather than about biology, and that non-detection of this protein class should not be read as absence.

Whether these observations leave room for VEGF as a stratified rather than a universal target is worth stating precisely. The compartmental finding rules out a universal target on biological grounds. What forecloses a stratified one is different in kind: identifying the patients in whom the configuration might be favourable would require measurements — receptor density on tumor endothelium, interstitial ligand concentration in the lesion — that are not available here or elsewhere. Between-patient variation of the magnitude reported here means that an unselected trial population contains patients with very different ligand burdens, and a subgroup effect could in principle be diluted; blockade is also predicted to improve rather than impair anti-tumor immunity, which makes a VEGF-high subgroup a coherent hypothesis for combination with checkpoint inhibition. Selecting such a subgroup, however, requires an assay that reliably measures the analyte in the compartment used for selection, and none of the compartments examined here provides one for tissue. VEGF-A was recovered from 42 of 156 specimens in a single acquisition batch, so three quarters of patients would have no measurable value; the quantity recovered reports specimen composition as much as disease state; serum was uncoupled from paired fluid and approximately 500-fold lower; and the signaling receptor was recovered from 1.1% of specimens, so a ligand-high patient may still lack the responsive compartment. If a stratified hypothesis is to be tested, the implication of these data is that the analyte should be measured in an accessible fluid compartment adjacent to the lesion rather than in tissue lysate or in blood, and that receptor status would need to be established separately. We regard this as a direction for assay development rather than a conclusion of the present study.

One interpretive framework that would accommodate both the clinical and the biological observations is that cyst fluid VEGF-A reflects the driver pathway and the anatomy of the lesion rather than its grade. SCN carries VHL inactivation in the majority of sporadic cases[69,70], and VHL loss stabilizes hypoxia-inducible factor independently of oxygen[71–74]; prior work has reported VEGF-A and VEGF receptor 2 overexpression in SCN cyst tissue[75]. Progression within IPMN proceeds through KRAS, GNAS, TP53 and SMAD4[76–78], none of which acts on the VHL-HIF axis, which would predict the poor sensitivity for invasion observed here. We advance this only as a hypothesis consistent with prior work. Neither single-cell cohort contains SCN, the three platforms use separate patients, and we did not relate the VHL status of any resected lesion to its own cyst fluid VEGF-A concentration. In the surveillance cohort, where VHL testing was recorded, VEGF-A did not differ significantly between lesions with and without a detected VHL alteration, though that comparison rests on 6 altered cases. Testing the framework would require VHL genotyping and VEGF-A measurement in the same lesions.

This organization is also consistent with the trial record, without establishing causation. A pathway whose receptor-associated signatures are confined to a minority compartment, whose ligand is supplied from several host cell types rather than the epithelial compartment, and whose stromal context expresses angiogenesis-inhibitory genes is not an obvious rate-limiting target, and the trials of bevacizumab, axitinib, aflibercept and sorafenib produced a small progression-free survival effect without an overall survival effect[27–32,79–81], against a positive sunitinib result in the hypervascular neuroendocrine setting[33]. A reasonable question is whether affinity tuning, or multivalent design could recover selectivity despite the broad expression of the neuropilins, since superselectivity arguments show that weak multivalent binders can discriminate sharply between surfaces of differing receptor density [[CITE: Martinez-Veracoechea & Frenkel 2011 PNAS; Dubacheva 2023 Acc Chem Res — NEW RECORDS]]. That mechanism requires an onset receptor density to discriminate against, which has not been measured for KDR in this disease, and it degrades in the presence of non-specific interactions. That reasoning does not rescue this target, and the reason is the arrangement of the receptors rather than the strength of the interaction. Superselectivity exploits a density difference between the surface to be bound and the surface to be spared. Here the receptor-bearing compartment is the vascular endothelium in both tumor and normal tissue, so a conjugate directed at KDR would engage the same cell type in each. Selectivity would then have to rest on a difference in receptor density between tumor and normal endothelium — which these data do not measure, and which would have to be established before such a conjugate could be designed. The problem is compounded for photochemical delivery, where the spared tissue lies inside the illuminated field rather than elsewhere in the body. A density-based strategy would require a receptor whose abundance differs between tumor and normal endothelium, which is a different claim from the one these data support. Establishing that endogenous inhibition limits the response to VEGF blockade would require functional perturbation or spatially resolved receptor occupancy, neither available here. For the same reason we draw no conclusions about VEGF-based ligand-directed delivery, which turns on receptor availability at the surface of malignant cells.

One implication of this compartmental assignment is worth separating from the negative conclusion. The finding that constrains tumour-cell-directed delivery does not constrain delivery to the compartments that do carry the receptors. NRP1 is recovered from 99.7% of specimens, appears in macrophage as well as endothelial leading edges, and tracks endothelial content closely; a construct accepting uptake by endothelium and myeloid cells rather than requiring epithelial specificity would be addressing a compartment these data show to be receptor-bearing. Whether that is therapeutically useful depends on the payload and on whether the stromal and vascular compartments are the intended target, which is a different claim from the one tested here and one we do not evaluate.

Two methodological points generalize. In the single-cell data, disease-associated change in VEGFA appears as a change in the proportion of expressing cells rather than in the level per cell, so analyses summarizing only mean expression will miss it; the tissue detection gradient points the same way but does not survive adjustment for proteome depth, and we do not rest the point on it. And detection-based readouts in untargeted proteomics are vulnerable to proteome depth and acquisition batch, which should be reported whenever detection proportion is used as an outcome.

The cyst fluid cohort is the specimen series already reported in J Am Coll Surg 2021; 233:426-434[15], which also reported that neither the biomarker risk scores, nor their predictions correlated with dysplastic grade in IPMN. The present work therefore adds a reanalysis of those specimens rather than new clinical data, and the diagnostic performance figures should be read as a re-expression of a published result at the same thresholds, not as independent confirmation. The three platforms were applied to separate patient groups and no patient contributes to more than one, so the integration is conceptual rather than within-subject and tissue detection could not be correlated with fluid concentration in the same individual. Neither single-cell cohort contains serous cystic neoplasm. This was a design choice rather than an omission, for the reason given in the Introduction, but it does mean that the interpretive framework offered in the Discussion is not demonstrated by these data; nor did any lesion have its VHL status related to its own cyst fluid VEGF-A concentration. Testing it would require VHL genotyping and VEGF-A measurement in the same lesions.

In the tissue proteome, histologic group is confounded with acquisition batch as described, invasive IPMN contributes 8 specimens, and the surviving detection trend is not significant after adjustment for proteome depth. No spatial validation by immunohistochemistry, multiplex immunofluorescence or in situ hybridisation was performed, so cellular assignment of ligand and receptor in tissue sections, and in situ localization of the stromal inhibitors, remain inferred rather than observed.

Fluid and serum specimens were assayed as single determinations without replicate wells or inter-plate quality controls, so precision is estimated only from re-assay of 8 specimens after an additional freeze-thaw cycle and from the manufacturer's published coefficients of variation; spike-recovery and parallelism in cyst fluid matrix were not assessed. Serum rather than plasma was used, and platelet-derived VEGF released during clotting contributes to serum concentrations; platelet counts and hemolysis indices were not available, so the serum values should be read as showing that serum does not reproduce the fluid signal rather than as a calibrated estimate of circulating VEGF-A. The resected cohort is enriched for lesions selected for operation and therefore over-represents higher-risk disease relative to a surveillance population. Predictive values depend on the composition of this surgical series and should be re-estimated in the population in which the test would be used; confidence intervals for the threshold-free summaries were not computed, those for the operating points are given in Table 3b.

No conclusion here is isoform-resolved: three-prime-biased single-cell chemistry cannot resolve VEGF-A splice isoforms, the proteomic search space contained only the canonical sequence, and sandwich immunoassays sum isoforms of differing compartmental behavior and, for the exon 8a and 8b families, of opposing angiogenic activity.

#### Supplementary Note 5. Further limitations

Two limitations bear directly on the interpretation. Mass-spectrometry recovery is not a measure of receptor protein at the cell surface, and leading-edge membership is a ranking rather than a measurement; both establish compartmental assignment rather than excluding low-level expression, and spatial confirmation by immunohistochemistry or multiplex immunofluorescence in these specimens has not been performed, although antibody-based localization of KDR to endothelium in independent normal-tissue cohorts is concordant[42]. The measurement that would settle the question for KDR directly is targeted acquisition, by parallel or selected reaction monitoring with membrane enrichment, which addresses detectability rather than requiring new specimens; the receptor-class comparison reported above removes the generic explanation for non-recovery but does not replace that experiment. Neither single-cell cohort contains serous cystic neoplasm, so the fluid concentrations in that diagnosis are not accompanied by cellular data; published single-cell and proteogenomic surveys of pancreatic cancer provide the wider context for the cohorts used here and for the fibroblast and macrophage states they contain[52–56], and formal ligand-receptor inference frameworks[57,58] would test the compartmental assignment more directly than the marker-ranking approach used here. In GSE197177 the adjacent normal group comprises a single specimen from a single patient while all four patients contribute tumor tissue, so every comparison of tumor against adjacent normal in that cohort rests on one normal specimen and the patient random effect cannot absorb between-patient variation; condition-level statements in that cohort are reported for completeness and the claims about change with disease rest on GSE278688 and on the tissue proteome (Supplementary Note 1). The three platforms were applied to separate patient groups and no patient contributes to more than one, so the integration is conceptual rather than within-subject. In the tissue proteome, histologic group is confounded with acquisition batch, and the dispersion analysis is therefore restricted to a single plate and run window. Finally, nothing here is isoform-resolved: three-prime-biased single-cell chemistry cannot resolve VEGF-A splice variants, the proteomic search space contained only the canonical sequence, and sandwich immunoassay sums isoforms of differing compartmental behavior and, for the exon 8a and 8b families, of opposing angiogenic activity[44–46,59].

### Supplementary references

References cited in Supplementary Notes 2 to 5 are formatted as EndNote fields. Select all and use Update Citations and Bibliography in the EndNote tab to renumber them and generate the bibliography for this document.
